# Insights into the Population Genetics of Sudden Infant Death Syndrome from Exome Sequencing in the Chicago Infant Mortality Study

**DOI:** 10.64898/2026.12.11.26369976

**Authors:** Marcin K. Lubocki, Josyf C. Mychaleckyj, Paul Campolieto, Cornelius Normeshie, Emily Farber, Chad M. Aldridge, Uma Nayak, Suna Onengut-Gumuscu, Keith L. Keene, Fern R. Hauck

**Affiliations:** Department of Genome Sciences, University of Virginia School of Medicine, Charlottesville, VA, USA; Intercollegiate Faculty of Biotechnology, University of Gdańsk, Gdańsk, Poland; Department of Family Medicine, University of Virginia School of Medicine, Charlottesville, VA, USA; Department of Neurology, University of Virginia School of Medicine, Charlottesville, VA, USA; Department of Biology, East Carolina University, Greenville, NC, USA

**Keywords:** genomics, clinical genetics, sudden unexpected infant death, pediatrics, pediatric genetics, population genetics, whole exome sequencing, variant interpretation

## Abstract

The precise role and architecture of genetics in the etiology of Sudden Infant Death Syndrome (SIDS) remains uncertain. Previous studies have largely focused on clinically-validated genes and variants in European ancestry studies. We analyzed whole-exome sequence data from 332 predominantly African-American deceased infants from the Chicago Infant Mortality Study. Combining a modern pathogenicity pipeline with empirical minor allele frequency (MAF) threshold searches, we found that an ultra-rare threshold of MAF <2.5×10^-6^ maximized the variant enrichment in SIDS cases for unselected exome genes (+8.6%). The majority of these variants were not found in gnomAD-v4.1.1 which suggested that they could be enriched for de novo mutations. For variants in a curated disease gene list, a slightly relaxed threshold of MAF<5×10^-5^ was found for maximal SIDS enrichment (+5.8%). We found no overlap of our sets of enriched variants with 8 previously published studies of sudden pediatric death, and almost no overlap of precise variants amongst any of the studies. When combined with our population genetic model, these results indicated that genetically susceptible SIDS infants likely carry ultra-rare, private, highly pathogenic dominant variants, enriched in de novo mutations, or slightly less rare variants segregating within recent clan generations. Collectively, these variants mutate and segregate locally but likely have high negative fitness and are rapidly selected out of a population as they arise, therefore there is very little or no overlap of specific predicted pathogenic variants between studies. This implies that meaningful replication will be most successful at the gene- rather than variant-level.

## INTRODUCTION

Despite the fact that Sudden Infant Death Syndrome (SIDS) has been recognized as a separate diagnosis category of sudden unexpected infant deaths for more than 50 years^1^, the etiology underlying this syndrome is still uncertain. Accumulating evidence suggests that SIDS cases are a heterogeneous group of infants whose early deaths are the result of underlying intrinsic vulnerability that results in the same early demise without obvious attributable cause after thorough post-mortem examination, but the exact subtypes, their incidence, and discriminating risk factors are still not defined.

Genetic susceptibility almost certainly contributes to at least a subset of these deaths, and given the rareness of SIDS incidence^2^, evidence that SIDS cases cluster in families^3,4^, and that minority race is a risk factor^5,6^, a genetic cause focused on rare pathogenic variants is a reasonable hypothesis to explain at least some of the findings. However, the genetic architecture of SIDS/SUDI (Sudden Unexpected Death in Infancy) risk is still poorly understood and major gaps remain.

To date, genetic studies on SIDS and SUDI have focused on populations of European ancestry^7–9^, leaving an important gap in understanding whether these findings can be generalized to other populations. Because SIDS is rare and the populations with the highest burden are under-represented, most genetic studies have too few cases to estimate ancestry-specific allele frequencies; to detect modest polygenic or oligogenic effects; or to test gene–environment interactions with known extrinsic risk factors. This issue is not unique to SUDI research but reflects a broader challenge in genetic and genomic studies, where diverse populations are often underrepresented^10^. Such underrepresentation can exacerbate existing health disparities by failing to capture population-specific genetic variants, particularly as research increasingly focuses on rare variants^11^. For determination of rare variant pathogenicity, the lack of diverse ancestries in clinical variant databases can result in overlooking evidence of benign consequence contrary to European-biased data that suggests rare variants^12^. Variant frequency filtering and pathogenicity classification are therefore less reliable for infants of non-European ancestry and this can produce both false-positive and missed diagnoses, and may widen existing disparities^13^.

To address this gap, we conducted exome sequencing analysis of infants from the Chicago Infant Mortality Study (CIMS), a unique study because all SUDI and SIDS deceased infants were ascertained under the same protocol, from the same urban subdivision of Cook County over 2.5 years, and therefore constituted a sudden death cohort from the total live births in the Chicago City subdivision. The cohort included approximately 70% African-American infants making it a unique resource for exploring the genetic basis of SIDS in this underrepresented population. Lacking parent trio exome data and to improve accuracy in identifying pathogenic variants, we applied a suite of clinically recommended *in silico* tools designed to evaluate the likelihood of pathogenicity for different types of variants. Our selection of tools and thresholds was guided by a comprehensive review of the scientific literature and adherence to clinical guidelines from the American College of Medical Genetics^14^ and the Association for Clinical Genomic Science^15^. Our overarching goals were to analyze the rare variant population genetic architecture of the sudden infant deaths and contribute results from an underrepresented African-American population to the corpus of SIDS and SUDI research on genetic risk.

## MATERIALS AND METHODS

### Clinical definitions

Sudden unexpected death in infancy (SUDI) is the death of an infant aged one year or younger which has no obvious cause before investigation, but which may subsequently be explained^16^. After detailed case investigation, these deaths may be assigned a diagnosis and a likely cause including Sudden Infant Death Syndrome (SIDS), or they remain Undetermined/Unknown where the evidence is insufficient.

### Study design and participants

The Chicago Infant Mortality Study (CIMS) was a population-based, prospective, case-control study conducted between November 1993 and April 1996 in metropolitan Chicago, Cook County, Illinois, to examine the risk factors for SIDS among a primarily Black population^17–19^. At the time, Chicago had one of the highest SIDS incidence rates in the US and an annual live birth rate of about 55,000 (http://www.idph.state.il.us/health/bdmd/birth1.htm). The post-mortem death scene, autopsy, and diagnostic processes have been described in detail elsewhere^20^. The Office of the Cook County Medical Examiner (ME) gave a final diagnosis for each infant as SIDS or other cause; the non-SIDS cases were later categorized into one of 11 other diagnosis groups (discussed in Results). CIMS is a unique study for research into the genetics of SIDS/SUDI because there was 100% ascertainment rate for reported SIDS and SUDI cases over the study duration by virtue of the 1977 Illinois Coroner’s Act requirement to refer all infant sudden death cases to the ME. This meant that the CIMS SIDS/SUDI cases were effectively a Cook County (Chicago) cohort of sudden infant death, while the original CIMS controls were matched living infants. The CIMS cases were aged from birth to one year at death for whom the ME case assessment had determined the cause of death (COD) to be SIDS. Other ascertained cases, deceased between one month and one year with ME determined non-SIDS COD were post-neonatal deaths, referred to here as non-SIDS SUDI cases (NS-SUDI). A small proportion of the infant cases had an ‘Undetermined’ COD from the ME, due to insufficient or conflicting evidence. These were later reviewed under the research study protocol to attempt to ascribe a diagnosis for research analysis purposes, but some remained Undetermined after review^20^.

For this genetic ancillary study of CIMS, genetic cases were defined as deceased CIMS infants diagnosed as SIDS cases while the genetic controls were deceased infants determined to have a NS-SUDI COD. The genetic study did not sample the original CIMS living controls. The NS-SUDI genetic controls were deceased, age-range matched, and ascertained under the same study protocol as the SIDS cases. Previous genetic studies into SIDS/SUDI/SUDC (Sudden Unexpected Death in Children) either did not compare with controls^9^; used pragmatic adult control genetic data from publicly available or other genome-wide sequencing programs^21–24^; or compared with healthy child controls^25^. As we show later, use of adult data controls increases the risk of ascertainment and survival bias in comparisons of genetic frequencies or in risk allele burden tests and opens the possibility of misattribution of variants that are depleted post-infancy; by definition, these should not be attributable to SIDS risk. In contrast CIMS infants were all clinically diagnosed by the ME and study staff, and the NS-SUDI control infants provided an age range-matched background rate for the occurrence of genetic variants in infants who suddenly died of causes other than SIDS. Since the sample was comprised of infants under one year of age, male and female sex was that assigned at birth.

### Study ethics

CIMS was approved by a steering committee consisting of 14 representatives from participating institutions and other experts on infant mortality and urban minority health. The Chicago Department of Public Health and Office of the Medical Examiner of Cook County approved the components in which they participated. Protocols conducted through the ME (autopsy, death scene investigation, and medical record review) were routine parts of the investigation of sudden unexpected infant death and did not require informed consent. Informed consent was obtained from deceased infant family participants for follow-up interviews^17^. The CIMS protocol was approved by the institutional review boards of the Loyola University Medical Center and University of Virginia (UVA).

### DNA extraction and quality control

In the absence of blood buffy coat from the autopsies, DNA was extracted from autopsy heart and liver specimens at the University of Virginia Genome Sciences Laboratory using tissue homogenization. After DNA extraction, 359 samples (325 from heart and 34 from liver) had reasonable DNA yield, and sample aliquots of DNA (target 50ul @20ng/ul, minimum 1ug) were prepared and shipped to Psomagen (Psomagen Inc, Rockville, MD) for exome sequencing. The DNA was screened on an Agilent Tapestation for DNA integrity Number (DIN), with DIN > 7.0 preferred. Four samples were found to be of low quality and were re-extracted. The four replaced samples had a DIN between 6.0 and 7.0 but were carried forward into sequencing library preparation based on previous work suggesting that DIN<7.0 can still result in successful exome sequencing^26^. A Nanodrop8000 8-sample spectrophotometer (Thermo Fisher Scientific) was used to quantify the DNA. All samples had A260/280≥1.7.

### Exome sequencing and quality control

Psomagen prepared exome-enriched sequencing libraries using the Illumina SureSelectXT Reagent Kit, Human All Exon V8, according to published vendor protocols, and both fragment size (target insert size 250-400bp) and library quantitation quality were checked prior to sequencing. The indexed libraries were pooled for runs on a NovaSeq6000 S4 (151bp PE). The total target exome mapping region was 40.5 Megabases (hg38 assembly), corresponding to an estimated 62.2 Megabases (1.7% of genome) of expected coverage, including non-target regions of the genome with >95% homology, and with 50bp 5’ and 3’ padding added to each non-overlapping region to account for captured library sequence overhang. The target sample mean depth of coverage was 150X to ensure comprehensive coverage.

### Sequence processing and germline variant calling

The sample paired-end fastq files were transferred from Psomagen and uploaded into Illumina BaseSpace cloud for DRAGEN (Dynamic Read Analysis for GENomics) mapping and alignment against the hg38 graph reference with alternate chromosome masking, and subsequent machine learning-enhanced variant calling (DRAGEN V3.10.4) yielding a 359 sample VCF File. (The performance characteristics of the release are available at https://support.illumina.com/content/dam/illumina-support/documents/downloads/software/dragen/release-notes/200016065_01_DRAGEN_3_10_4_Customer_Release_Notes.pdf). The DRAGEN probabilistic mixture model estimates of cross-sample contamination applied to all samples identified one sample with >1% DNA contamination (24%) which was dropped.

### Post-sequencing sample quality control

We tested for sex discrepancies which might have resulted from errors during entry of original study data, autopsy sample mislabeling, DNA preparation, or electronic data processing, by employing a digital cytogenetic approach. We used SAMTOOLS 1.16.1 to count all primary mapped reads aligned to the autosomal, X, and Y chromosomes for each sample bam file output by DRAGEN and calculated the X/Auto and Y/Auto read count ratios for each sample. These ratios were then normalized to the expected X/Auto and Y/Auto values based on the total size of the expected capture intervals on the autosomes, X, and Y chromosomes. A plot of normalized X/Auto vs Y/Auto colored by study database sex then transparently revealed misclassified samples as well as possible aneuploidy or contamination (Supplemental Figure S1). To look for cryptic sample duplicates and closely related infants, we ran KING^27^ on the maximal autosomal genotype data set having converted the VCF file to PLINK 1.9^28^ formatted bfiles. Putative duplicate/MZ twin pairs, full siblings, and half siblings were identified by the standard KING approach of comparing half-integer thresholds of pairwise kinship coefficients versus proportion of variants with zero IBS sharing. All sex discrepancies and cryptic relationships were checked against the study clinical databases.

### Common variant supervised principal component analysis (PCA) for genetic ancestry

Data from the 1000 Genomes Project (1KG) phase3 release data (version date 2013/05/02) was downloaded (ftp://ftp-trace.ncbi.nih.gov/1000genomes/ftp/release/20130502), filtered for sample relatedness and MAF > 1% (details in ^29^). Intersection of the post-QC CIMS WES SNP (MAF ≥0.05) with the 1KG data resulted in 46,372 autosomal SNPs after linkage disequilibrium thinning. The principal component basis set was generated from the 2,534 1KG samples and the study samples were projected onto these axes.

### Germline variant annotation and filtering pipeline to predict pathogenicity

The resulting exome VCF file was annotated using Variant Effect Predictor (VEP) Ensembl version 112 ^30^ including plugins for REVEL ^31^, AlphaMissense ^32^, SpliceAI ^33^, LOFTEE ^34^ and LOEUF ^34^. This version contained gencode v24 gene models and v37 Matched Annotation from NCBI and EMBL-EBI (MANE) transcripts ^35^; continental population allele frequencies from the gnomAD v2.1.1 exome database (derived from 125K sequenced exomes) supplemented with the latest gnomAD v4.1.1 allele frequencies from 416K UK Biobank and 314K non-UK Biobank exomes ^34^; Clinvar database version Oct 2023; and NCBI dbSNP v156. Pre-filtering of variants included requiring VEP IMPACT to be HIGH or MODERATE; and non-missing MANE transcript annotation for each variant. This is further described in Supplemental Methods. To predict the pathogenic consequence of each variant we utilized APPRIS/MANE Select criteria to identify the most likely pathogenic transcript of all alternative transcripts for each gene coding for the main cellular isoform^36^ and used this to ‘de-replicate’ the VEP-annotated variant file.

The filtered VEP file was further refined to retain only rare variants such that the minor allele frequency (MAF) of a retained variant satisfied max(gnomADe_XXX) < 0.01 where this included v4.1.1 exome MAF from 8 ancestries, XXX = AFR (African/African American), AMR (Latino), ASJ (Ashkenazi Jewish), EAS (East Asian), FIN (Finnish), NFE (non-Finnish European), MID (Mideast), SAS (South Asian) in the two separate exome data sets (UK Biobank and non-UK Biobank) for a total of 16 ancestry-x-exome data sets.

If a study VEP variant matched a poor quality gnomAD-v4.1.1 variant (gnomAD VCF FILTER != ‘PASS’) the variant was dropped; if it did not match any gnomAD variants the variant was retained with max gnomAD MAF=0. Variants were then categorized into two groups, missense variants (MVs) i.e. amino acid-changing, and protein disrupting variants (PDVs), which included all more deleterious consequences such as altering stop codons; altering the open reading frame; and changes at predicted splice donor or acceptor sites. Subsequently, both variant groups underwent further filtering steps to generate the baseline predicted pathogenic variant (PPV) sets of variants and predicted risk genotypes, full details in Supplementary Methods. The filtering included: predicted Ensembl variant impact rating; drop MVs with REVEL scores <0.7 ^31^, or if a REVEL score was unavailable, AlphaMissense was substituted dropping variants <0.564 ^32^; PDVs classified as low-confidence (LC) by LOFTEE were dropped but if LOFTEE annotations were unavailable, the LOEUF constraint was substituted and LOEUF <0.35 were dropped^34^. Variants lacking REVEL, AlphaMissense and LOFTEE/LOEUF scores were excluded from further analysis. If the VEP Consequence included ‘splice’ designation, we filtered those variants using SpliceAI, excluding variants with score <0.2. Finally, post-hoc, we manually reviewed the total counts of predicted risk variants and noted that 5 HLA-region variants were present at high frequency and/or with inconsistent allele frequencies in v4.1.1 and dropped these.

For clinical genetic annotation, we used the VEP CLIN_SIG variable for the most likely germline pathogenic variants based on the ClinVar standards for germline aggregate records (RCV and VCV) https://www.ncbi.nlm.nih.gov/clinvar/docs/clinsig/. We designated a variant as pathogenic or likely pathogenic (P/LP) based on strict interpretation of the VEP CLIN_SIG field contents: MUST contain at least one of ’pathogenic’, ’likely_pathogenic’, ’pathogenic/likely_pathogenic’, ’likely_pathogenic/pathogenic’ AND could also contain: ’not_provided’, ’risk_factor’, ’likely_risk_allele’, ’established_risk_allele’. If the field contained any other conflicting code it was not considered P/LP. Variants occurring in the curated disease categories were also checked against VariantValidator.^37,38^

### Curation of disease gene sets

We developed a curated list of SIDS/sudden infant death relevant disease genes based on the cardiometabolic panel in Neubauer et al^9^, extended with genes assigned to that disease in the KEGG Disease Database (version last updated January 26, 2024).^39^ For each disease entry, related genes were extracted, including details on disease subtypes, and whether present in the ACMG list of genes. We supplemented this with genes associated with Sudden Unexpected Death in Epilepsy (SUDEP) in children based on Whitney et al.^40^ The finalized disease gene set included genes for cardiopulmonary, metabolic, connective tissue, and muscular degeneration syndromes and conditions, and is available in Supplemental Table S1.

### Infinite sites model estimate of variants discovered by exome sequencing

Under the standard neutral infinite sites model^41^, the expected number of segregating sites (variants) present in a sample of N human genomes can be estimated using the Watterson harmonic estimator ^42^:

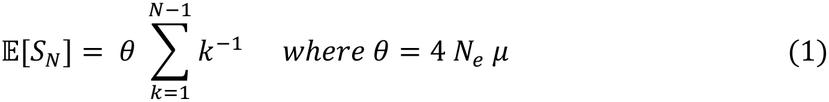

Assuming standard values for the effective size of the ancestral human population (*N_e_*∼ 10,000) and human mutation rate (*μ*) of 1.2 ×10^-8^ /haploid base pair/generation, the expected number of new discovered sites (Δ*S*) from exome sequencing an additional Δ*N* human samples with total exome size of 33 Megabases is:

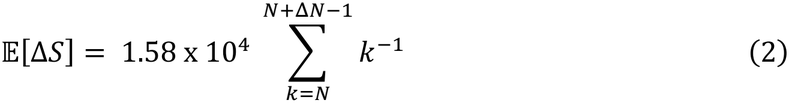

*Population genetics model of sudden death in infants through to young adults* Motivated by the CIMS cohort of sudden infant death cases, we developed a population genetic model for SIDS risk variants to include the possibility that an allele may be depleted from a live birth cohort through post-SIDS (age > 1 year) mortality, eg. SUDC or SUDY, sudden unexpected death in childhood or young adults. Under our model, infants in a live birth cohort after one year of age will have experienced one of four outcomes:

1. SIDS: SIDS Death (after ME review)
2. NS: Non-SIDS SUDI Death (explained after ME review, eg accidental asphyxiation, physical trauma)
3. ODI: Other Death in Infancy

a. Perinatal death, not referred to the ME as a SIDS/SUDI case
b. Deaths that remained undetermined (after ME review)
c. c. Expected deaths (eg congenital, prematurity, in-patient, etc) that were not ME reportable.
4. Alive

If *I*^(SIDS)^, *I*^(NS)^, *I*^(ODI)^ are the total incidence fractions of the first three outcomes, then the proportion alive at one year is [*1 - I*^(SIDS)^ - *I*^(NS)^ - *I*^(ODI)^ ]. If a dominant genetic variant (k) is causal for SIDS death, then the SIDS incidence fraction attributable to the variant at one year of age is:

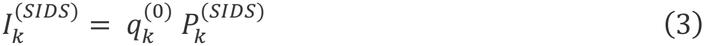

where q_k_^(0)^ is the frequency of the k variant risk allele in the live birth cohort and P_k_^(SIDS)^ is the penetrance of the allele in the SIDS cases. A risk variant (k) that is causal and fully penetrant for SIDS will have P^(SIDS)^_k_ = 1, will be subject to absolute negative selection, and will be depleted from the population such that etiologic cases can only arise through de novo mutation:

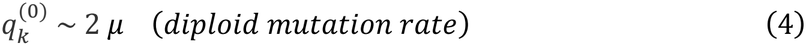

If the variant is only partially penetrant, mutation-selection balance could theoretically result in a higher (but still rare) allele frequency^43,44^:

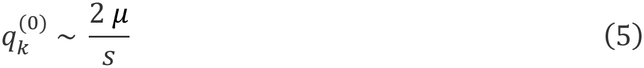

where s is the genetic variant selection coefficient (<1). If f^(SIDS)^_k_ is the fraction of all SIDS cases that are attributable to variant k, then:

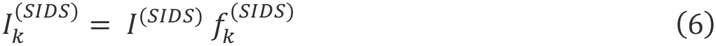

and f^(SIDS)^_k_ is also equal to the expected risk allele frequency in the SIDS cases from the live birth cohort, q^(SIDS)^_k_, hence:

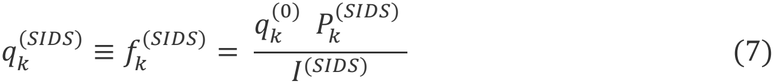

A risk variant (k) that is causal and fully penetrant for SIDS will have P^(SIDS)^_k_ = 1 and is a risk factor that does not conform to the SIDS triple risk model; conversely a variant that has no influence in SIDS etiology will have P^(SIDS)^_k_ = 0. The model accommodates true triple risk genetic vulnerability factors that are temporally environment-dependent through a non-binary intermediate penetrance between 0 and 1 that depends on the frequency of the obligate co-occurring environment for expression of the mortality allele. Analogous equations describe the incidence and allele frequency in the NS and ODI mortality groups, if they are influenced by genetics. Amongst the original cohort surviving Alive at 1 year of age, the allele frequency, q_k_^(1)^ is given by:

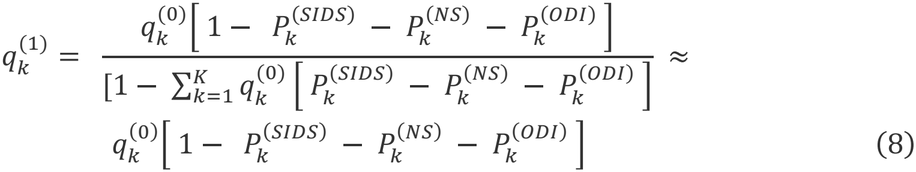

where the approximate identity is valid if the total fractional sudden death incidence attributable to all etiologic genetic variants is small, eg < 10%. A variant that is fully penetrant for SIDS with no influence in the NS or ODI groups will have:

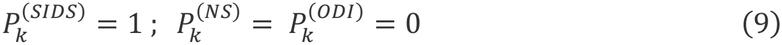

and the allele should be wholly absent. This more general model allows for a variant to have pleiotropic and varying non-binary effects in different mortality age groups. If an Alive infant carrying variant k survives, they may still be at risk for Sudden Unexpected Death in the Young (SUDY) or Other Death in the Young (ODY) which may be wholly or partially influenced by genetic variant k. We define ‘Young’ as a young adult (eg age 25) who is younger than a large majority of sample ages in a general population database such as 1000 genomes or gnomAD^34^. The distinction between SUDC and SUDY is not pertinent here, but a simple extension of these equations can be applied to separate risk in different age groups, if data permits. Similar to (8), the allele frequency of the surviving young adult members of the original live birth cohort is given by:

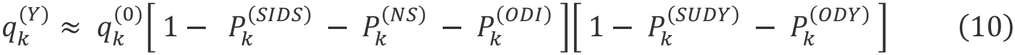

The frequency of variant k in a general population database such as 1000 genomes or gnomAD is given by:

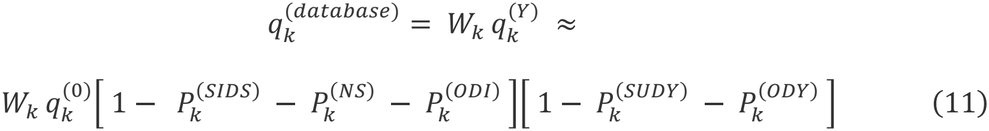

where W_k_ is a variant-dependent database selective ascertainment factor, for example an inverse selection probability, relative to the live birth cohort. This simplified model assumes that the live birth cohort frequency is constant across studies, ancestries, and several recent generations. More complex models can be developed to sum over the heterogeneity, but this simplified model contains the essential factors that may bias individual variant or variant burden testing for SIDS or SUDI-associated variants; heterogeneity would render the bias even more complex to dissect.

### Testing rare variant carrier counts (variant burden) for SIDS/SUDI association

In Supplemental Methods we briefly review the statistical genetic burden analysis of a case-control study either using a log-linear count (poisson) model to test association of study group with mean variants carried, or, using a 2×2 exact test, often Fisher’s conditional test. For a poisson model, the sufficient statistic-related rare variant allele frequency comparison is:

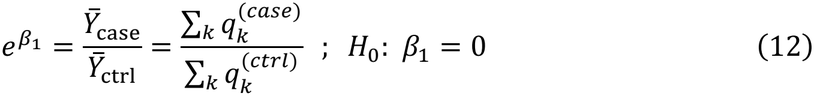

where *β*_1_is the case-control group regression model parameter. In this CIMS genetic study with SIDS cases and NS controls drawn from the same live birth cohort, using equation (5):

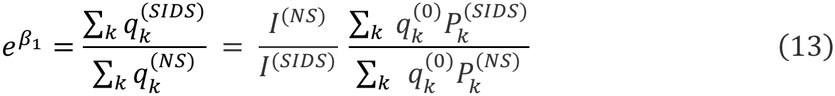

Since the study sampled from a specific geographic locale (county subdivision), the case-control birth cohort allele frequencies are matched and a non-zero associated regression parameter will result if *P*^(*SIDS*)^_*k*_ > 0, hence the study provides an unbiased estimate of genetic rare variant enrichment in the SIDS cases versus the non-SIDS SUDI controls.

In a study where the cases were ascertained in a smaller single study but are tested against a convenience set of available general adult population controls, the association test parameter under a poisson model is:

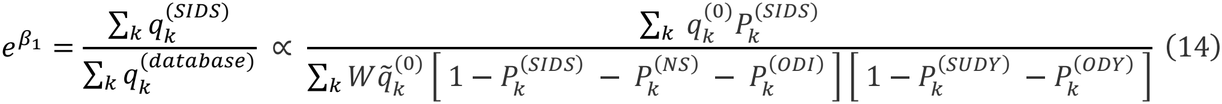

and *q̃*^(0)^_*k*_ is an averaged variant frequency in the combined set of birth cohorts whose adults contributed to the database, which may differ from the value in the local selected cases (*q*^(0)^_*k*_). If instead, a 2×2 contingency table analysis were performed (asymptotically equivalent to a logistic regression score test):

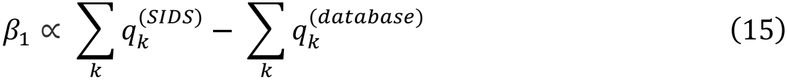

In a typical study, a selected set of rare variants carried by the cases under test {k=1,..K} are presumed to be etiologic with at least one {*P^(SIDS)^_k_* > 0}. In either test, it is the ratio or difference of the sum of the rare allele frequencies that drives a non-zero case-control association and it is easy to see so that a number of circumstances can result in a significant, but biased, non-zero parameter (*β*_1_ ≠ 0). Under an ultra-rare de novo mutation (DNM) model, a variant present in cases is hypothesized to be causal, but which is benign, may generate a false-positive result simply because the variant has never mutated in control populations as an exposure and appears to be depleted, ie an effective mismatch in (*q*^(0)^_*k*_, *q̃*^(0)^_*k*_). More generally, a variant that is systematically under-represented in the control sample database because of ascertainment (*W_k_*), eg debilitating chronic disease, but which has no role in sudden unexpected death, could also be a source of false positives. Variants that are influential in sudden death in childhood/young adults (*P*^(*SUDY*)^_*k*_ > 0) or causal in other deaths in the young (ODY) that are not considered sudden and unexpected (*P*^(*ODY*)^_*k*_ > 0) could be falsely ascribed an effect in infants. This is likely less serious if the study goal is to test for genetic variants in SUDI/SUDY at any young age. This analysis generalizes to other study designs, eg a combined case set of SIDS and Non-SIDS SUDI tested against older controls.

### Other Statistical analysis

We used python 3.12 and R 4.5.1^45^ for all tabulation and statistical analyses. The R package Exact was used for 2×2 computations.^46^ Since all 2×2 table counts of risk genotypes were conditioned on group totals we expected the standard Fisher test p-values to be conservative and preferred Boschloo’s 2×2 test as a computationally feasible unconditional exact 2×2 test^47,48^. Our primary hypotheses centered on identifying genetic enrichment in the SIDS case group rather than in the controls. At the outset of the project, we knew that power would be an issue, similar to all other single clinic/center-based rare disease exome or whole genome sequencing surveys for sudden infant/pediatric death with only hundreds of total case samples, hence we pre-specified 1-sided case-control inference tests of enrichment in SIDS genetic cases compared to NS-SUDI genetic controls. If we saw an interesting enrichment in controls vs cases, we considered this to be a secondary post-hoc observation, requiring a more stringent alpha=0.01 threshold. For analysis of predicted pathogenic variant burden by genetic ancestry, we modeled the counts carried by each infant as a poisson count process with the GLM mean covariates as infant sex, the first three genome-wide principal component scores and log(genotype rate), the latter adjusting for differential missing genotypes. The comparison of greatest interest for CIMS was the relative variant burden for non-African (approximately ‘European’) vs African infants and the regression coefficient for principal component 1 (PC1) measured the mean gradient of change in number of variants for each unit of PC1. To standardize, we converted the regression coefficient to measure the mean ratio of variants in a hypothetical non-African infant, (approximately the PC1 African centroid) versus a similar hypothetical non-African infant (with PC1 at the European centroid). Where quoted, P-values were extracted from a Wald test under a quasi-poisson model.

### Use of artificial intelligence

Generative agentic AI was used for literature-based data synthesis and development of some graphics. All AI use was supervised under chain of reasoning models requiring assertions and associations to be supported with prior scholarship and a second (or even third) independent frontier model was used to cross-verify the first. Finally, results were manually reviewed.

## RESULTS

### Sequencing, quality control, and germline variant filtering for predicted pathogenicity

From the original 469 SIDS and other SUDI cases ascertained in CIMS, there were 364 unique heart and liver samples linked to the minimum necessary phenotype information, from which we obtained exome reads for 359 DNA samples (76.5%). After sample sequence quality control to identify: contamination; discrepant study and genetically-inferred sample sex; and cryptic relationships/duplicates, we were left with 332 high-quality samples (further details in Supplemental Information). We retained one inferred full sibling pair and one DZ twin pair. The samples had comprehensive exome coverage with a mean sample read depth range of 122-223x with mean of 140x (Table 1). After annotating using VEP and selecting a single APPRIS/MANE transcript per gene as most likely biologically relevant^36^ we were left with 209K transcript-filtered variants, 91% of which were missense (MVs) (Tables 1 and S2).

**Table 1.** Summary of the variant discovery and filtering proces.

|  | **CIMS (N=332)** |
|---|---|
| Exome Sequencing Coverage, mean (range) | 140x (122 – 223) |
| Total Variants | 823,342 |
| *IMPACT/APPRIS+MANE Transcript-filtered Variants* |  |
| Unique variants | 209,739 |
| Missense variants (MVs) | 191,849 |
| Protein disrupting variants (PDVs) | 17,890 |
| Unique genes<sup>3</sup> | 18,127 |
| *Predicted Pathogenic Variants (PPVs)* |  |
| Unique variants | 7,558 |
| Total risk genotypes<sup>1</sup> | 10,891 |
| Risk homozygotes | 30 |
| Unique missense variants (MVs) | 7,390 |
| Missense variant risk genotypes | 10,619 |
| Unique protein disrupting variants (PDVs) | 168 |
| Protein disrupting variant risk genotypes | 272 |
| Risk genotypes carried per infant, mean [95% CI] | 32.8 [20.3, 45.3] |
| Risk genotypes carried per infant, range | 13 - 47 |
| Risk alleles carried per infant, mean [95% CI] | 32.9 [20.3, 45.4] |
| Risk alleles carried per infant, range | 13 - 47 |
| Unique genes<sup>3</sup> | 5,032 |
| *PPVs not found in gnomAD v4.1.1 (max MAF=0)* |  |
| Unique variants without a match | 131 |
| Total risk genotypes without a match | 140 |
| Unmatched PPVs carried per infant, mean [95% CI] | 0.42 [0.37, 0.48] |
| Infants carrying 1+ unmatched PPVs | 107 |
| Unique genes with unmatched variants<sup>3</sup> | 128 |
| *Curated Disease Genes PPV subset* |  |
| Unique disease gene variants | 177 |
| Total disease gene risk genotypes<sup>1</sup> | 231 |
| Infants carrying 1+ disease gene variants | 167 |
| Unique disease genes<sup>3</sup> | 99 |
| *ClinVar P/LP PPV subset<sup>2</sup>* |  |
| Unique P/LP variants | 76 |
| Total P/LP risk genotypes<sup>1</sup> | 88 |
| Infants carrying 1+ P/LP variants | 74 |
| Unique P/LP genes<sup>3</sup> | 73 |

<sup>1</sup> A risk genotype is a PPV genotype carried by an infant with 1 or 2 risk alleles
<sup>2</sup> ClinVar P/LP =: CLIN\_SIG contains at least one of { 'pathogenic', 'likely\_pathogenic', 'pathogenic/likely\_pathogenic' , 'likely\_pathogenic/pathogenic'} AND may only contain one or more these in addition: {'not\_provided', 'risk\_factor', 'likely\_risk\_allele', 'established\_risk\_allele'}
<sup>3</sup> Unique genes is the total number of genes that contain any risk genotypes in that PPV subset.

We applied a detailed set of predictive filtering steps to identify variants that were most likely to be pathogenic and established a baseline dataset filtered using gnomAD v4.1.1 at an initial rare maximum MAF =0.01 (8 ancestries x 2 gnomAD subsets), Figure 1. The rare MAF threshold was chosen to interrogate the effect of changing MAF filtering threshold and to enable plausible capture of recessive, digenic, or environment-dependent higher frequency variants that might be missed under a very stringent threshold. This filtering step resulted in 7,558 unique predicted pathogenic variants (PPVs) with 10,891 predicted risk genotypes (one or two risk alleles) in the 332 infants. These variants were enriched for MVs (97%) relative to PDVs with a mean of 32.8 risk genotypes (range 13-47) in the infants. For brevity ‘risk allele’ or ‘risk genotype’ implies predicted risk in this study. The ratio of filtered PPVs to original raw variants was 7558/823,342 ∼1/109 and ratio to the de-replicated, transcript-filtered set was 7558/209,739 ∼1/28.

**Figure 1.**
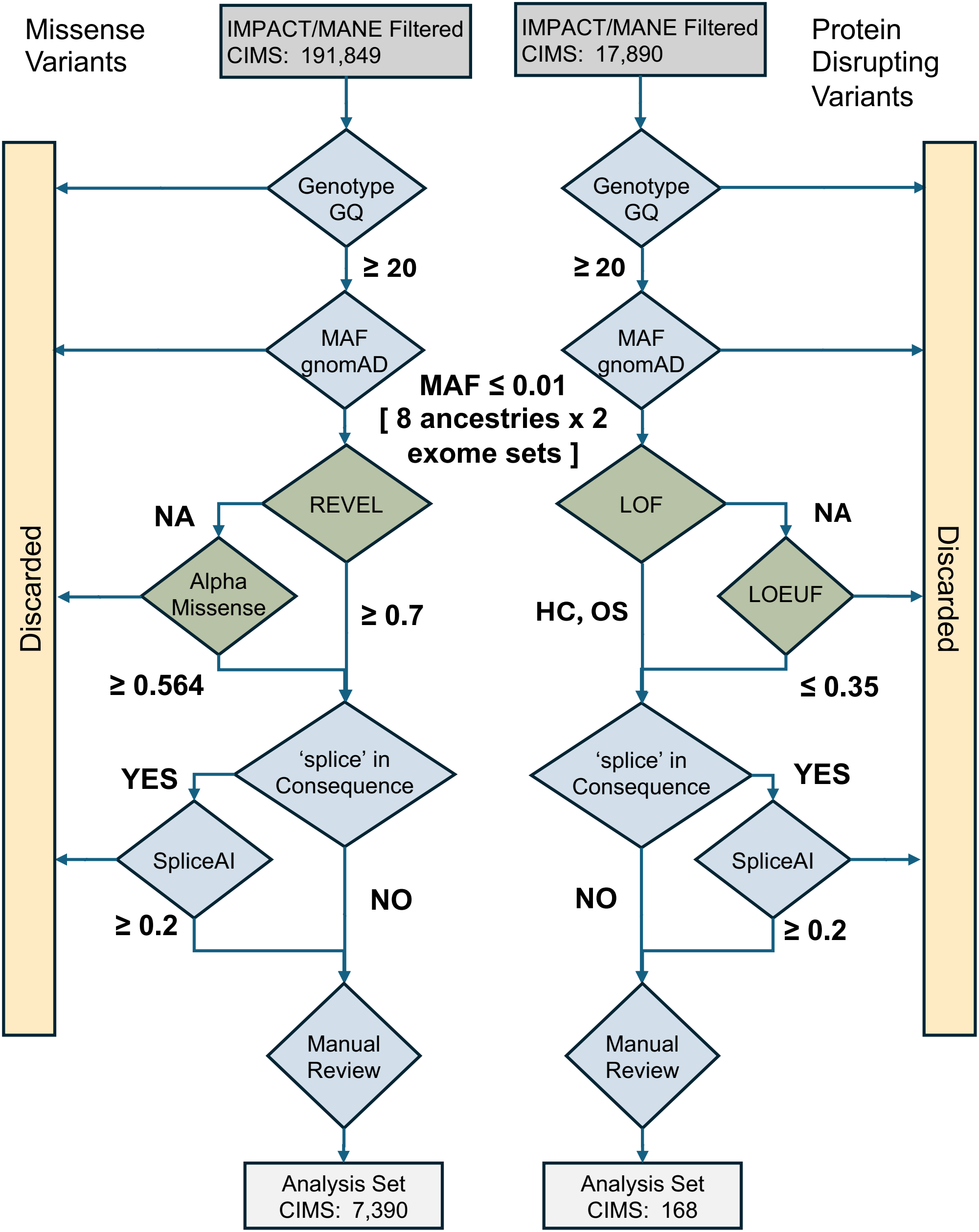
Pipelines used for identifying predicted pathogenic variants in Missense (MV) and Protein Disrupting (PDV) classes from the initial filtered input sets of variants. The input counts are the total variants found after sequencing QC and APRIS/MANE dereplicated VEP-annotated variant files. The analysis counts are those after the process and used as the baseline PPV data set for further population genetic analysis.

### Clinical characteristics of SIDS cases vs NS-SUDI controls

CIMS was a unique study opportunity in that the genetic controls were deceased infants that were ascertained from the same live birth cohort, under the same study protocol as the SIDS cases; were age-range matched (< 1 year); and were assessed through the same medical examiner’s office. All cases of SUDI-related death were ascertained in the same 2.5 year period (Nov 1993-Apr 1996)^17^, and this enabled a relatively unbiased identification of genetic variants that predisposed infants to risk of SIDS versus other SUDI explained cases (Methods). Table 2 summarizes the diagnosis groups and clinical characteristics of the analysis set of 198 SIDS cases and 134 non-SIDS SUDI (NS-SUDI) controls. We separated the 12 NS-SUDI controls assigned a ‘Congenital’ diagnosis by the ME as possibly being enriched for genetic etiology and the 16 ‘Undetermined’ non-SIDS controls that could not confidently be assigned a diagnosis at death after expert research review. We removed both subsets from analyses where known diagnosis or COD was important. The largest control diagnosis groups were Respiratory infection (23%), Injury (23%), and Asphyxia (21%), Table 2. Three-quarters (74%) of the infants were Black (original study race data) and 30% were premature.

**Table 2.**
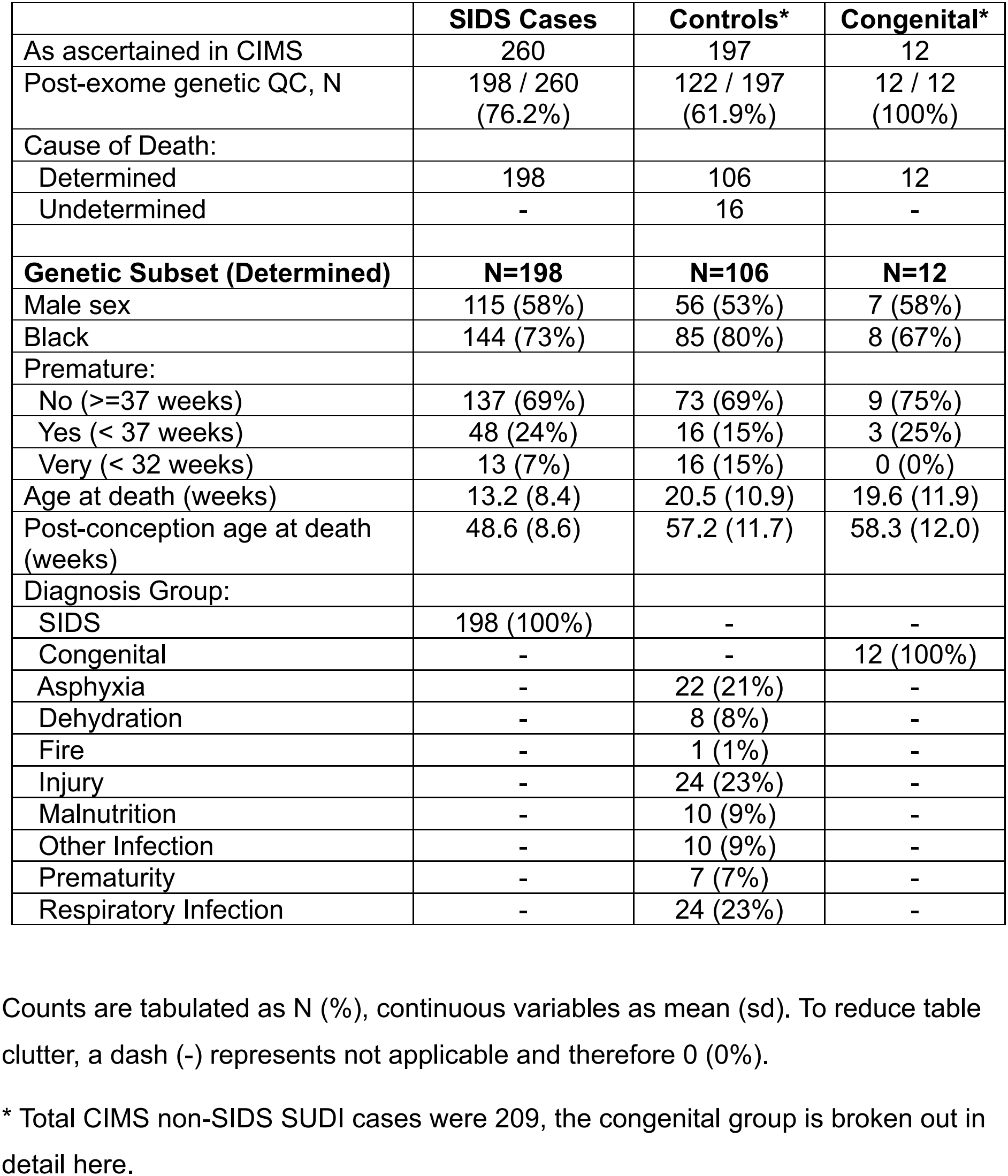
Characteristics of the clinical and genetic study groups.

|  | **SIDS Cases** | **Controls\*** | **Congenital\*** |
|---|---|---|---|
| As ascertained in CIMS | 260 | 197 | 12 |
| Post-exome genetic QC, N | 198 / 260 (76.2%) | 122 / 197 (61.9%) | 12 / 12 (100%) |
| Cause of Death: |  |  |  |
| Determined | 198 | 106 | 12 |
| Undetermined | - | 16 | - |
| **Genetic Subset (Determined)** | **N=198** | **N=106** | **N=12** |
| Male sex | 115 (58%) | 56 (53%) | 7 (58%) |
| Black | 144 (73%) | 85 (80%) | 8 (67%) |
| Premature: |  |  |  |
| No (>=37 weeks) | 137 (69%) | 73 (69%) | 9 (75%) |
| Yes (< 37 weeks) | 48 (24%) | 16 (15%) | 3 (25%) |
| Very (< 32 weeks) | 13 (7%) | 16 (15%) | 0 (0%) |
| Age at death (weeks) | 13.2 (8.4) | 20.5 (10.9) | 19.6 (11.9) |
| Post-conception age at death (weeks) | 48.6 (8.6) | 57.2 (11.7) | 58.3 (12.0) |
| Diagnosis Group: |  |  |  |
| SIDS | 198 (100%) | - | - |
| Congenital | - | - | 12 (100%) |
| Asphyxia | - | 22 (21%) | - |
| Dehydration | - | 8 (8%) | - |
| Fire | - | 1 (1%) | - |
| Injury | - | 24 (23%) | - |
| Malnutrition | - | 10 (9%) | - |
| Other Infection | - | 10 (9%) | - |
| Prematurity | - | 7 (7%) | - |
| Respiratory Infection | - | 24 (23%) | - |

Counts are tabulated as N (%), continuous variables as mean (sd). To reduce table clutter, a dash (-) represents not applicable and therefore 0 (0%).
\* Total CIMS non-SIDS SUDI cases were 209, the congenital group is broken out in detail here.

### Curated disease gene list for targeted hypotheses

We curated a disease gene list based on the Neubauer cardiometabolic genes^9^, enriched with additional genes in the same disease categories and with SUDEP (Epilepsy) added, for testing pre-specified hypotheses of disease enrichment (Supplemental Table S1). The list contained 36 disease categories with 262 unique genes for 316 unique disease category-x-gene entries. Dilated and hypertrophic cardiomyopathies (DCM 52 genes, HCM 29 genes) had the most entries, while *SCN5A* (5 categories) and *ACTC1* (4 categories) were the most frequently represented genes. (Tables S3). There were 231 total PPV risk genotypes in 28/36 disease categories (Table 1). Full non-identified genetic variant details are available in Supplemental Table S4.

### Genetic ancestry of study samples

We used the exome data to perform a common variant PCA to visualize and confirm the continental genetic ancestry of the participants, (Figure 2) by projecting the CIMS samples onto the genetic ancestral structure explained by the 2,534 1000 Genomes samples^29^. The CIMS genetic ancestry was consistent with the predominantly Black self-reported race, but with comprehensive evidence of recent admixture among the African, European and Hispanic/Latino clusters, and a few infants with predominantly East Asian/Indian subcontinent ancestry, as expected for a major US inner city. In the standard ‘tripod’ plot, principal component 1 (PC1) approximately measures the proportion of African ancestry from 100% (Panel A., PC1= -0.035 to 0% (non-AFR), PC1= +0.012, European centroid). PC2 approximately distinguishes the East-West Eurasian geographic axis with European and East Asian poles, while PC3 separates New World Hispanic/Latino populations from South Asian Indian subcontinent ancestries. We tested for differences in mean genetic ancestry measured by PC1, PC2, and PC3 between the SIDS cases and NS-SUDI controls and found no evidence for differences in the mean ancestry between the groups (t-tests, all P-value>0.15).

**Figure 2.**
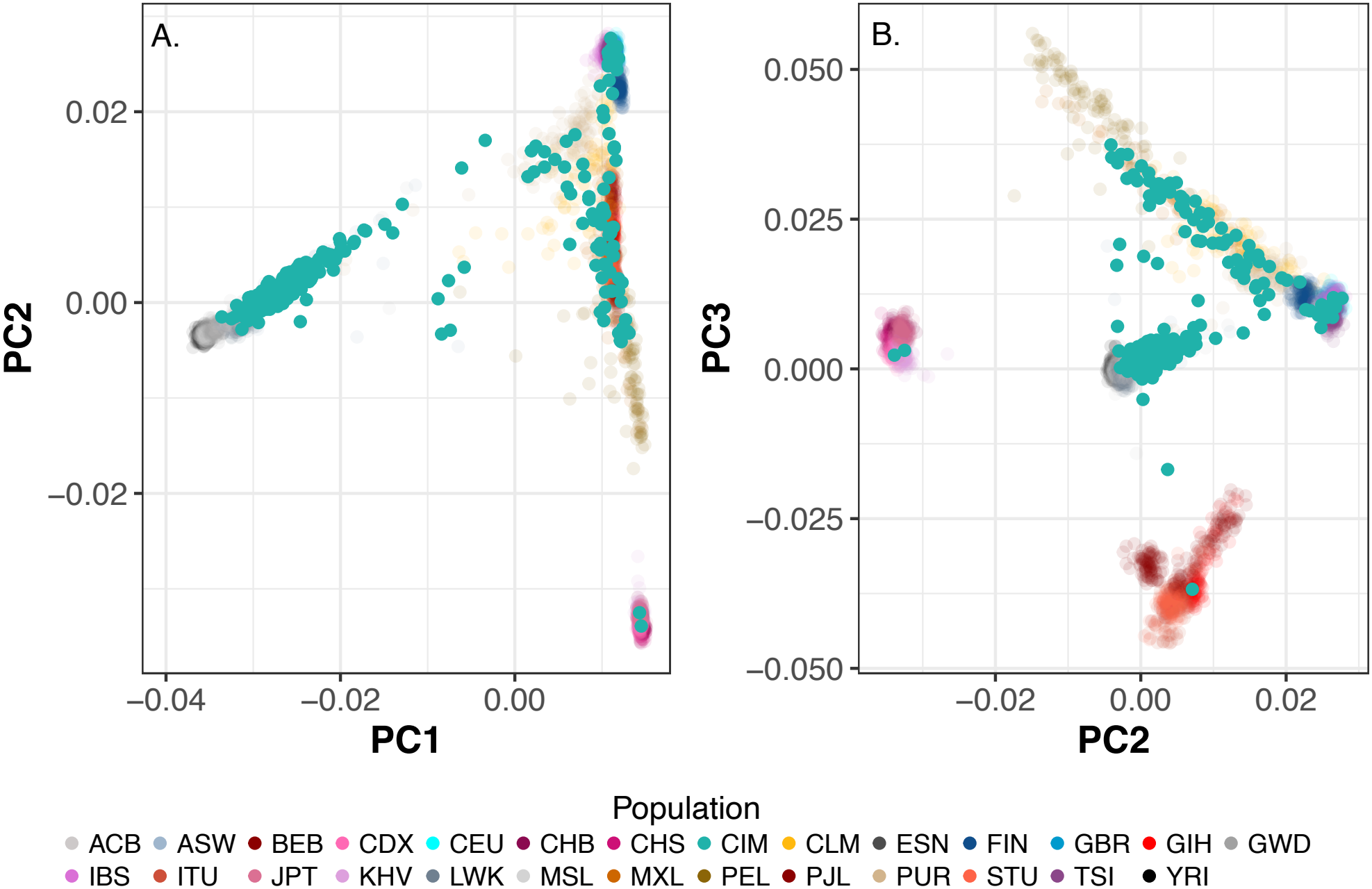
Supervised principal component analysis plots for CIMS (panel A. and B.). These were generated using high quality common variants from the exome sequencing intersected with 1000 genomes (1KG) data (phase 3 data, version date 2013/05/02). The PC basis set was defined by the 1KG samples with the CIMS samples projected thereon. The filled teal green dots are the CIMS samples respectively as indicated in the legend entry ‘CIM’ for A. and B.

### Population genetic model of SIDS/SUDI

Since the CIMS sudden death cases comprised a cohort of all SUDI cases in Cook County, Chicago from Nov 1993 to Apr 1996, this provided an opportunity to estimate local genetic epidemiological parameters for that 2.5 year time period, using a SIDS/SUDI population genetic incidence model we developed (Methods). Assuming that the post-QC whole-exome subset were an unbiased subset of the total SUDI cases (N=332/469, 70.8%) and using published historical Illinois Department of Public Health infant birth and mortality data, we estimated that a fully penetrant singleton risk allele present in the SIDS cases, but not the NS-SUDI controls, would have had a live birth population allele frequency [95% CI] of 9.4×10^-6^ [5.6 x 10^-6^, 3.0 x 10^-5^] (Table 3). This was very close to, and the 95% CI covered, the population frequency limit of a singleton risk allele of 7.2 x 10^-6^ (1/139,800). This suggested that if the SIDS genetic susceptibility variants in CIMS were singleton and private, they were also very likely to be ultra-rare variants in the Cook County/Chicago population, and possibly de novo mutations, such that a MAF threshold of ∼10^-6^ would be needed for screening pathogenicity in CIMS.

**Table 3.** Genetic epidemiological infant sudden death parameter estimates for Cook County (Chicago), IL, November 1993 to April 1996* per CIMS.

| **Epidemiology Parameter** | **Count or Estimate** | **Source Data, Percentage (Calculation)** |
|---|---|---|
| Total live births (K)** | 139.8 | 1994: 57.3K ; 1995: 54.5K<br>( Mean {1994, 1995} values x 2.5 )* |
| Total infant deaths | 1,749 |  |
| Total SUDI+SIDS diagnosed infants in CIMS | 469 | 26.8% (469/1749) |
| Total SIDS diagnosed infants in CIMS | 260 | 14.9% (260/1749) |
| SIDS+SUDI incidence fraction*** | 3.35 x 10<sup>-3</sup> | (469/139.8K) |
| SIDS incidence fraction*** | 1.86 x 10<sup>-3</sup> | (260/139.8K) |
| CDC US National SIDS incidence fraction^ | 0.95 x 10<sup>-3</sup> | 1994: 1.03 x 10<sup>-3</sup>; 1995: 0.87 x 10<sup>-3</sup><br>( Mean {1994, 1995} values x 2.5 )* |
| **Genetic Epidemiology Parameter** | **Count or Estimate** | **Source Data, Percentage (Calculation)** |
| Total SUDI+SIDS infants w/exome data post QC | 332 | 70.8% (332/469) |
| Total SIDS infants w/exome data post QC | 198 | 76.1% (198/260) |
| Study allele frequency, singleton heterozygote risk variant [95% CI]<sup>\$</sup> | 3.0 x 10<sup>-3</sup><br>[ 1.7 x 10<sup>-3</sup>, 0.011] | Total population: 469<br>(1/332) |
| Fraction of SIDS incident cases due to a hypothetical etiologic singleton (assumed fully penetrant) [95% CI]<sup>\$</sup> | 5.0 x 10<sup>-3</sup><br>[ 3.0 x10<sup>-3</sup>, 0.016] | Total population: 260<br>(1/198) |
| Etiologic SIDS singleton allele frequency in live birth cohort (assumed fully penetrant) [95% CI]<sup>\$</sup> | 9.4 x 10<sup>-6</sup><br>[5.6 x 10<sup>-6</sup>, 3.0 x 10<sup>-5</sup>] | (1.86 x 10<sup>-3</sup> x 1/198) |
| Population limit of risk allele frequency for a hypothetical etiologic singleton | 7.2 x 10<sup>-6</sup> | (1/139.8K) |

\* Total study ascertainment duration was 2.5 years so counts are totals for the 2.5 year period
\*\* Published Illinois Dept of Public Health 1994 and 1995 rates for Cook County, Chicago subdivision: https://www.idph.state.il.us/health/bdmd/birth1.htm
\*\*\* mean over 2.5 years, incidence up to one year of age as a fraction of live births
^ For comparison, mean of published Centers for Disease Control (CDC) 1994 and 1995 rates: https://www.cdc.gov/sudden-infant-death/data-research/data/sids-deaths-by-cause.html
^$^ 95% CI adjusted for finite population size

### Insights into SIDS genetic architecture through MAF filtering threshold analysis

The pathogenicity prediction pipeline identified a subset of the most likely pathogenic variants in the PPV data set, but pathogenicity is necessary but not sufficient here; plausible SIDS/SUDI candidate variants also have to confer postnatal infant lethality with consequences for population negative fitness. The CIMS population genetic model suggested an ultra-rare threshold would need to be applied beyond the rare MAF<0.01 threshold for the baseline PPV set. To test this, we used a series of maximum MAFs to further MAF-filter the CIMS PPV set. As in the baseline PPV set, the extra-stringent filtering used gnomAD database ancestry-stratified MAFs rather than CIMS sample MAFs because the CIMS genetic sample size (N=332) did not permit sufficiently granular ultra-rare allele frequency thresholds. We filtered CIMS PPV exome variants against the maximum gnomAD MAF of 16 exome ancestry groups as a proxy for increasing probability of pathogenicity and negative variant fitness in the residual variant set and measured the difference in proportions of variant carriers in the SIDS cases versus controls as a prediction measure of SIDS enrichment. We reasoned that this would also give insight into the rare variant risk genetic architecture of SIDS compared to the NS-SUDI controls.

Figure 3 shows plots of the fraction of SIDS cases and controls carrying a filtered PPV under dominant (hetero- or homozygous risk) and recessive (homozygous risk) models. For all exome-wide PPVs under a dominant risk model, the peak extra enrichment in the SIDS cases versus the controls occurred for a MAF threshold of 2.5×10^-6^ (Panels 3A. and B.) with 38% of SIDS infants and 29% of controls carrying at least one PPV (difference=+9%, 1-sided p-value=0.069) in accordance with the singleton population genetic model. When restricted to only curated disease genes, peak enrichment occurred at MAF=5×10^-5^, with 8.6% of SIDS and 2.8% of controls carrying one or more PPV genotypes (Panels 3C. and D., p-value=0.032). The corresponding recessive model analyses showed little evidence of a discrete SIDS enrichment peak (Panels 3E. and F.). The SIDS group was minimally enriched by 1% vs 0% for MAF < 2.5×10^-5^ corresponding to 2 individual SIDS infants PPV risk homozygote carriers (p-value=0.38). Detailed summary tables of these four varying-MAF models are in Supplementary Tables S5-S8 and the detailed tables of dominant risk variants with MAF lower than these thresholds are in S9 and S10. We also tested variations of the recessive model as a function of max MAF: compound heterozygote (infant carried 2+ PPV risk genotypes in the same gene); and curated disease gene digenic models (infant carried 2+ PPV risk genotypes in any of the curated disease genes). These did not yield any further convincing insights. For exome-wide compound heterozygotes (amongst all PPVs) the first SIDS enrichment peak was +0.5% compared to controls (MAF <2.5×10^-5^, p=0.61) while there was only a single infant compound heterozygote (control) carrying 2 variants amongst the curated disease genes up to MAF < 0.01. The curated disease gene digenic model had no SIDS enrichment relative to controls at any MAF threshold.

**Figure 3.**
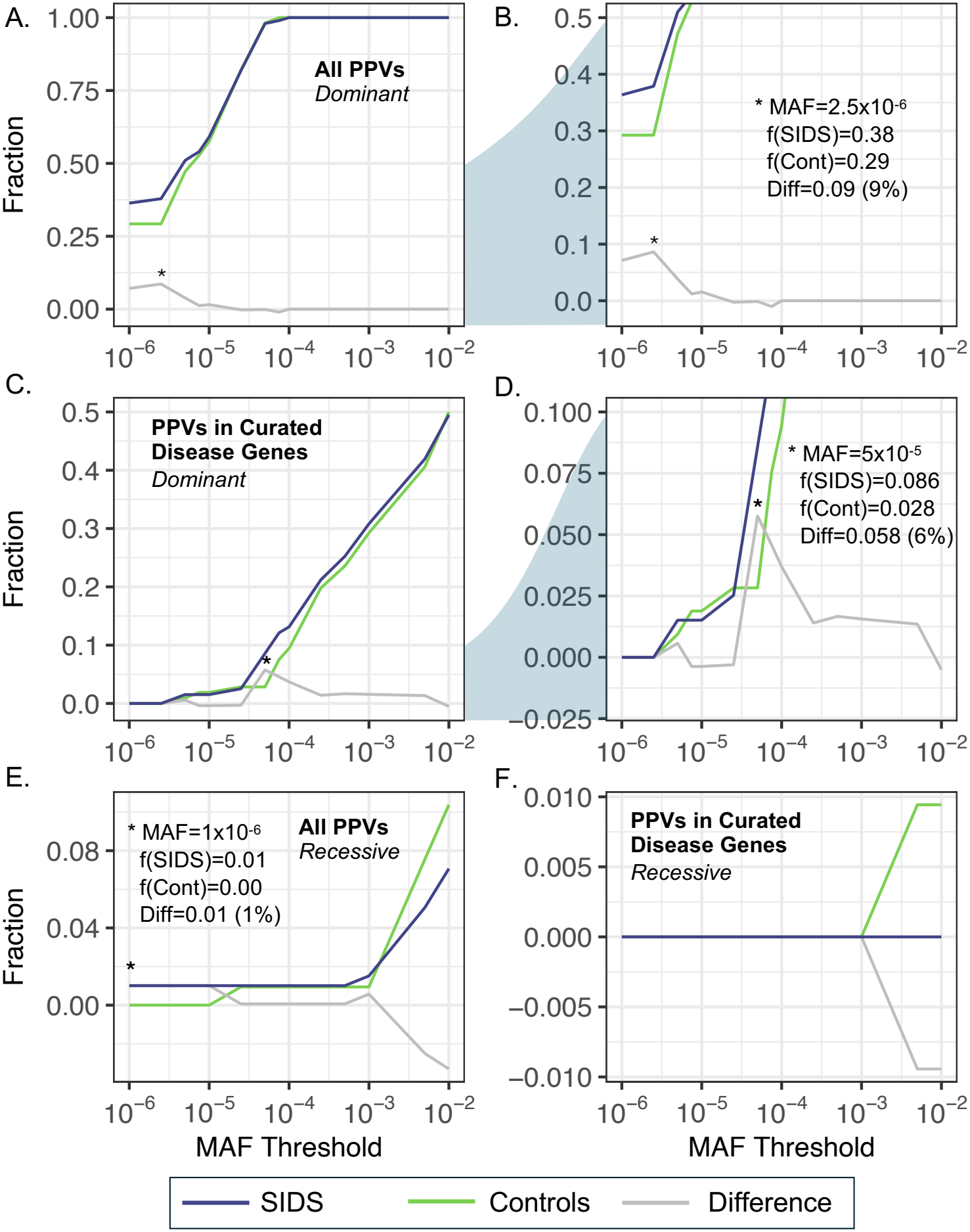
Change in the fraction of variant carriers in the SIDS Cases ‘SIDS’, NS-SUDI ‘Controls’, and their difference, as a function of maximum gnomAD minor allele frequency for PPV variant filtering, ‘MAF Threshold’. The panels show the results under different genetic models and insets. Where marked, ‘*’ shows a peak (maximum) in the Difference. A. All PPVs under a dominant model, carriers have 1+ predicted risk alleles for a variant. B. Inset copy of A., with details of the peak annotated. C. Similar to A., but also restricted to variants the curated disease gene set only. D. Inset copy of C. with details of the peak annotated. E. All PPVs under a recessive model, carriers have 2 predicted risk alleles for a variant. F. Similar model to E. but tested for recessive carriers of variants in the curated disease gene set only.

### Dominant private PPVs not in gnomAD v4.1.1 as candidate de novo mutations

The 153 SIDS-enriched ultra-rare PPV risk genotypes filtered at a max MAF threshold of 2.5×10^-6^ (Table S9) also included 140 genotypes across 131 unique variants that were not seen in gnomAD v4.1.1 (Table 1). In fact these variants drove most of the SIDS enrichment at the 2.5×10^-6^ threshold, 6.4% of the total 8.6%, Table 4. We assessed possible reasons for this. Under an unselected infinite sites model (Methods) the additional sample size of 332 exomes added to 16,740 African American exomes in gnomAD v4.1.1 would result in about 310 new exome sites discovered or 310/109 ∼3 new PPVs (Table 1, 823K total variants reduced to 7.5K PPVs in CIMS, x1/109 reduction), and for the larger European ancestry exomes, it would be even fewer, suggesting that this is not a consequence of lack of discovery saturation. These 131 variants were also potential candidates for de novo mutations (DNMs) in the CIMS infants or recent kin generations. There is ∼1 exome DNM per individual ^49,50^ so the expected total number of exome DNMs in the Cook County/Chicago population over 2.5 years was ∼139.8K (Table 3). Severe early onset development disorders caused by DNMs have an average prevalence of 0.2-0.5% of births^51^, so the lower end of this range as an estimate for SIDS would imply that a total of 139.8/500 ∼ 280 DNMs arose that were SIDS-causative. This is very consistent with the 131 variants seen, with only 50% lower incidence for additional stringency associated with sudden infant mortality. We tested for enrichment of the gnomAD-missing variants in the SIDS cases (67/198=34%) versus NS-SUDI controls (29/106=27%). The estimated 6% enrichment of SIDS infant carriers relative to NS-SUDI controls was not significant (p=0.09, 1-sided), Table 4, but clearly was a driver of the much of the ultra-rare SIDS excess burden. We looked for additional evidence that these variants could have contributed to infant lethality. There was no evidence that the SIDS cases were enriched for carriers of 2 or more of these missing variants (Table 4, p-value=0.73), but 7 of the variants were repeated in two or more infants (Table 5) and all of these variants had high genotype quality (DQ) and more than adequate depth coverage (DP). We found that 2 of the shared variants were carried by a full sibling pair, one of which had a post-mortem diagnosis of SIDS and the other of congenital heart disease. There was no evidence for relatedness closer than 5th degree for all other pairs of infants carrying identical variants, inferred using the most sensitive KING IBD segmentation sharing method^27^. These shared private mutations are overwhelmingly likely to be due to local kinship (clan) relatedness, as transmitted DNMs or extremely rare local variants from parents, grandparents, or earlier. Having multiple sudden death cases carrying the same variant enhances the probability of genetic risk causation but distant relatedness (>4^th^ degree) requires transmission through multiple generations and renders these less likely to SUDI-pathogenic.

**Table 4.**
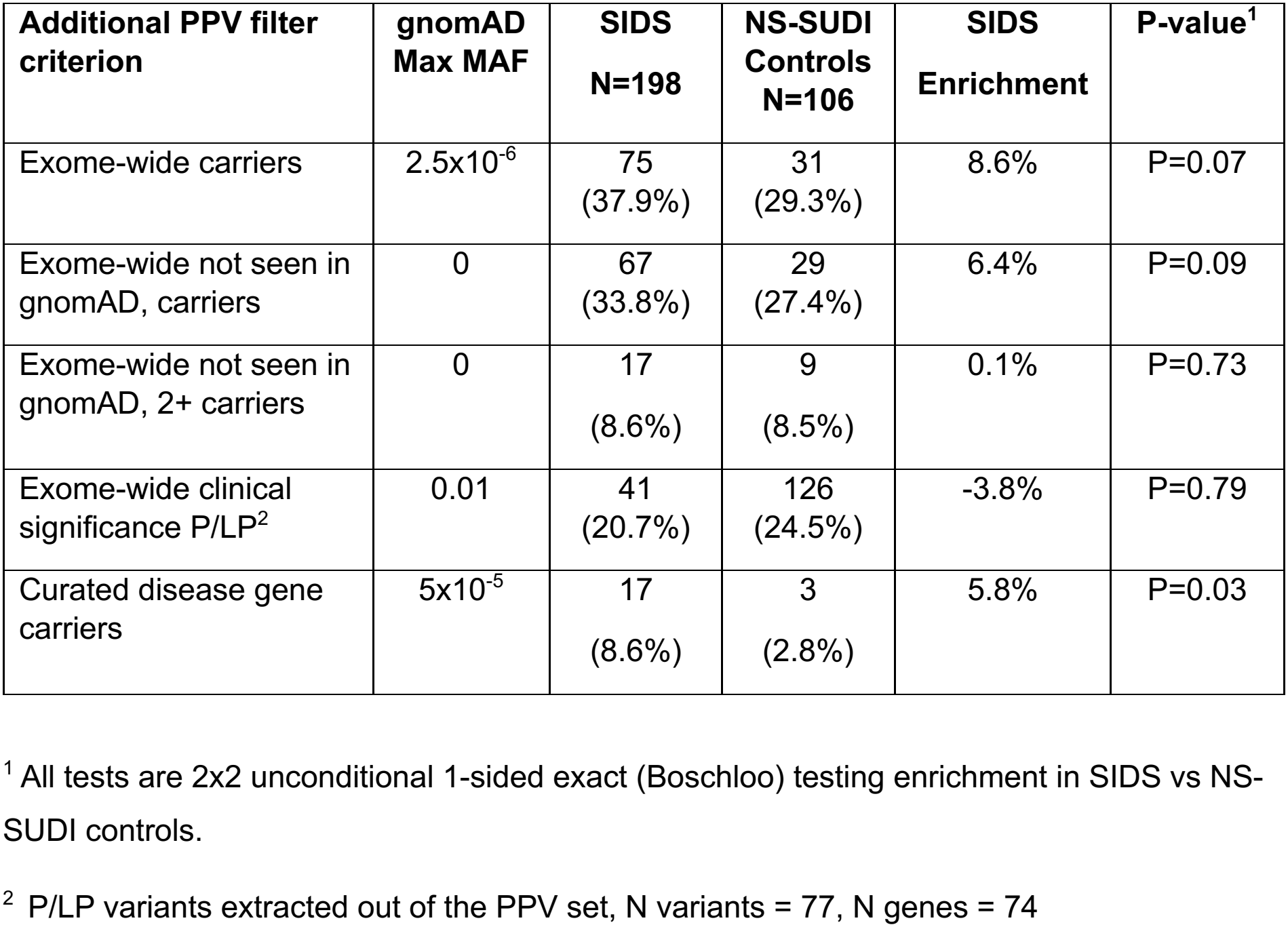
SIDS disease disk in CIMS associated with differing additionally-filtered subsets of PPVs. A risk variant is carried by an infant if the genotype has one or more risk alleles.

| **Additional PPV filter criterion** | **gnomAD Max MAF** | **SIDS<br>N=198** | **NS-SUDI Controls N=106** | **SIDS<br>Enrichment** | **P-value<sup>1</sup>** |
|---|---|---|---|---|---|
| Exome-wide carriers | 2.5x10<sup>-6</sup> | 75 (37.9%) | 31 (29.3%) | 8.6% | P=0.07 |
| Exome-wide not seen in gnomAD, carriers | 0 | 67 (33.8%) | 29 (27.4%) | 6.4% | P=0.09 |
| Exome-wide not seen in gnomAD, 2+ carriers | 0 | 17<br>(8.6%) | 9<br>(8.5%) | 0.1% | P=0.73 |
| Exome-wide clinical significance P/LP<sup>2</sup> | 0.01 | 41 (20.7%) | 126 (24.5%) | -3.8% | P=0.79 |
| Curated disease gene carriers | 5x10<sup>-5</sup> | 17<br>(8.6%) | 3<br>(2.8%) | 5.8% | P=0.03 |

<sup>1</sup> All tests are 2x2 unconditional 1-sided exact (Boschloo) testing enrichment in SIDS vs NS-SUDI controls.
<sup>2</sup> P/LP variants extracted out of the PPV set, N variants = 77, N genes = 74

**Table 5.** Dominant model variants missing in gnomAD v4.1.1 carried by more than one CIMS infant.

| ***Gene*** | **VAR_ID (hg38)** | **VCF GQ** | **VCF DP** | **Protein Change** | **Total** | **SIDS** | **Other** | **Other COD** | **Relatedness** |
|---|---|---|---|---|---|---|---|---|---|
| ***ASB4*** | 7_95528104_C_T | 47 (x2) | 154,242 | p.Ala260Val | 2 | 1 | 1 | Congenital Heart Disease | Full Sibs* |
| ***PIAS1*** | 15_68146575_C_T | 44,47 | 48,75 | p.Pro235Ser | 2 | 1 | 1 | Congenital Heart Disease | Full Sibs* |
| ***TECPR2*** | 14_102440474_G_C | 48 (x2) | 83,117 | p.Ala873Pro | 2 | 2 | - |  | < 4th degree |
| ***PKHD1*** | 6_51883194_A_G | 47,48 | 105 (x2) | p.Phe2417Leu | 2 | 2 | - |  | < 4th degree |
| ***GRIA4*** | 11_105903958_G_T | 48 (x2) | 62,86 | p.Asp344Tyr | 2 | 1 | 1 | Undetermined | < 4th degree |
| ***MAS1*** | 6_159907215_T_C | 45,48 | 109,114 | p.Leu87Ser | 2 | 1 | 1 | Broncho-pneumonia | < 4th degree |
| ***C21orf140*** | 21_34400515_C_G | 48 (x4) | 230-253 | p.Trp186Cys | 4 | 3 | 1 | Cocaine intoxication | All < 4th degree |

VAR\_ID is CHR\_POS\_REF\_ALT
VCF GQ are the Phred-scaled individual genotype quality scores. The lowest quality risk genotype (44) has a probability of 10<sup>-4.4</sup> of being incorrect.
VCF DP are the read coverage depths for the variants after filtering poor quality reads and those missing their obligate pair read.
Relatedness was estimated using the most sensitive KING IBD segment algorithm.
\* The same sib pair carries both risk alleles

### No evidence for general Clinvar pathogenic risk burden in SIDS cases versus controls

We also tested the hypothesis that SIDS risk was associated with exome-wide enrichment of risk alleles additionally filtered to only variants of Pathogenic or Likely Pathogenic (P/LP) ClinVar clinical significance (not curated by disease). We found no evidence that SIDS risk was associated with a general additional burden of these Clinvar variants (Table 4, p-value=0.79).

### Ultra-rare PPVs in curated disease genes

We analyzed the set of filtered PPVs in our curated list of disease genes (max gnomAD MAF=5×10^-5^) and compared to the unrestricted whole exome filtered-PPVs (max gnomAD MAF=2.5×10^-6^). Other than the seven repeated ultra-rare exome variants reported above we found no additional repeated variants either in the curated gene variant set, nor any curated gene variants that met the whole-exome PPV max MAF. Three variants just missed the whole exome threshold with a maximum gnomAD MAF=2.9×10^-6^: *GYS2* (c.737G>C, p.Arg246Pro); *DEPDC5* (c.2731G>A, p.Glu911Lys); *AKAP9* (c.5647T>C, p.Phe1883Leu). This suggested that pathogenic variants in the whole exome PPV filtered set were almost entirely disjoint and separate from the pathogenic variants in the curated list of disease genes (max gnomAD MAF=5×10^-5^), Table 4. The higher empirical max MAF threshold for the curated disease genes was consistent with a lower penetrance in our population genetic model (equations (3) and (7)), with an order of magnitude estimate of 20x lower, although this does not account for differing gnomAD sample sizes, MAF confidence intervals, or the granularity of the screening MAF intervals. Conceptually, these results suggested that the set of higher penetrance ultra-rare pathogenic missing gnomAD variants, that could be enriched for DNMs, are separate from the slightly less rare, lower penetrance pathogenic variants in curated disease genes.

### Overlap of CIMS ultra-rare PPVs with 8 previous studies

We next compared the CIMS predicted risk variants sets derived from our two gnomAD data-selected MAF thresholds, exome-wide (2.5×10^-6^) and curated disease gene (5×10^-5^), to the main text and supplemental variant lists reported in 8 previous published studies of sudden infant or child death^9,21–25,52,53^. Across all nine studies we found only three identical variants that were reported in two different studies (defined as the same gene, cDNA position/alleles, and protein amino acid change (Supplemental Results). There was some evidence that the *SCN1A* (c.182T>C, p.Leu61Pro) variant reported in two studies may be the same participant ^22,25^, the evidence is indeterminant for the same participant for the other two variants (*TNNI3* c.574C>T, pArg192Cys and *SCN10A* (c.2617G>A, pVal873Met). Several of these studies report within-study occurrences of the same variant in different pediatric carriers, but without reporting the estimated degree of relationship between the carriers. As in CIMS, if these are ultra-rare, they are most likely to related as more distant kin and the alleles transmitted through one or more recent generations of the same pedigree which diminishes their probability of pathogenic sufficiency, or at least significantly decreases their penetrance. We concluded from this that not only are the CIMS candidate risk variants private within CIMS, but also that the total set of published variants across recent large sudden pediatric death studies are largely private at the local study disease level. This accords with a model of variants that locally arise through DNM but because they are highly penetrant and sufficient for sudden infant death, have high negative fitness, and are rapidly selected out of a population. Even those with lower penetrance of sudden death in infants or the young will also be gradually selected out of segregation, still relatively rapidly.

### PPV burden by African ancestry of SIDS and SUDI cases

Since CIMS was a uniquely predominantly African-American SIDS/SUDI study, we wanted to assess how the background genetic ancestry altered the burden of risk. Rather than identifying categorical genetic ancestry labels, we used principal component 1 (PC1) as a continuous measure of Non-African with African admixture, especially European-African admixture. Using the previous gnomAD MAF filtering thresholds as a proxy for increasing stringency of predicted pathogenicity and negative fitness, we regressed the count of MAF-filtered PPVs carried by each infant on their PC1 score, where the exponentiated regression parameter measured the fractional change in number of variants carried per unit change in PC1 score. This effect is shown plotted against the maximum ancestral gnomAD MAF (x-axis) in Figure 4A, but the effect size (y-axis) has been scaled to a unit change in PC1=0.047 (see PCA above, PC1= -0.035 to 0.012) representing the fractional change in mean number of variants of an infant of approximately 100% African ancestry compared to one of 0% African, (ie approx. 100% European ancestry). At higher gnomAD MAF thresholds (<10^-2^, 5×10^-3^) the mean number of rare PPVs carried was predicted to be significantly higher in African ancestry (ratio <1) consistent with higher rare genetic diversity in Africans^54^ but at intermediate MAF thresholds (7.5,5×10^-5^), the ratio inverted to be higher in European ancestry. Importantly, this trend seemed to reverse with even more stringent MAF filtering, showing a relative increase in mean number of ultra-rare variants in African ancestry, although the effect was not statistically significant different from unity. The SIDS cases separately displayed similar trends to combined SIDS+NS-SUDI controls albeit the SIDS case stratified analyses had less power than the joint set. The SIDS point estimated effect was smaller (higher variant count in African ancestry) than the combined at all MAF thresholds. The gnomAD v4.1.1 singleton frequency limits differed because of ancestry sample sizes (European, non-UKB=1/175054 =5.7×10^-6^; African/African American in UKB=1/7893 = 1.3×10^-4^; also African/African American in non-UKB=1/8847 = 1.1×10^-4^) (https://gnomad.broadinstitute.org/stats) and hypothesized that the reversal trend near the African and European gnomAD MAF limits could be artifactual. We repeated the analyses but substituted the percentile of the AlphaMissense (AM) variant prediction scores amongst the missense only PPVs as an intrinsic, population-independent measure of increasing pathogenicity instead of the gnomAD MAFs. We tuned the increasing probability of pathogenicity and negative variant fitness up to the top 1% percentile of highest AM pathogenicity score amongst our PPV set, Figure 4B (x-axis right to left). In this case, there was no intermediate reversal of the point estimate of the fractional change in variant count to >1 and at all variant pathogenicity score percentile thresholds, the mean number of variants carried was estimated to be higher in African ancestry versus European ancestry (ratio <1). The 95% CI generally increased to non-significance with smaller, predicted more pathogenic, variant sets, but was nominally significant for the SIDS group in the upper percentile of predicted MV pathogenicity. The same model run on the PDV set only (272 variants, no further filtering) similarly showed that the PC1 regression estimate implied the mean number of variants carried by a 100% African ancestry sample was about three times that of a 0% non-African, but the result was not significant (p=0.1).

**Figure 4.**
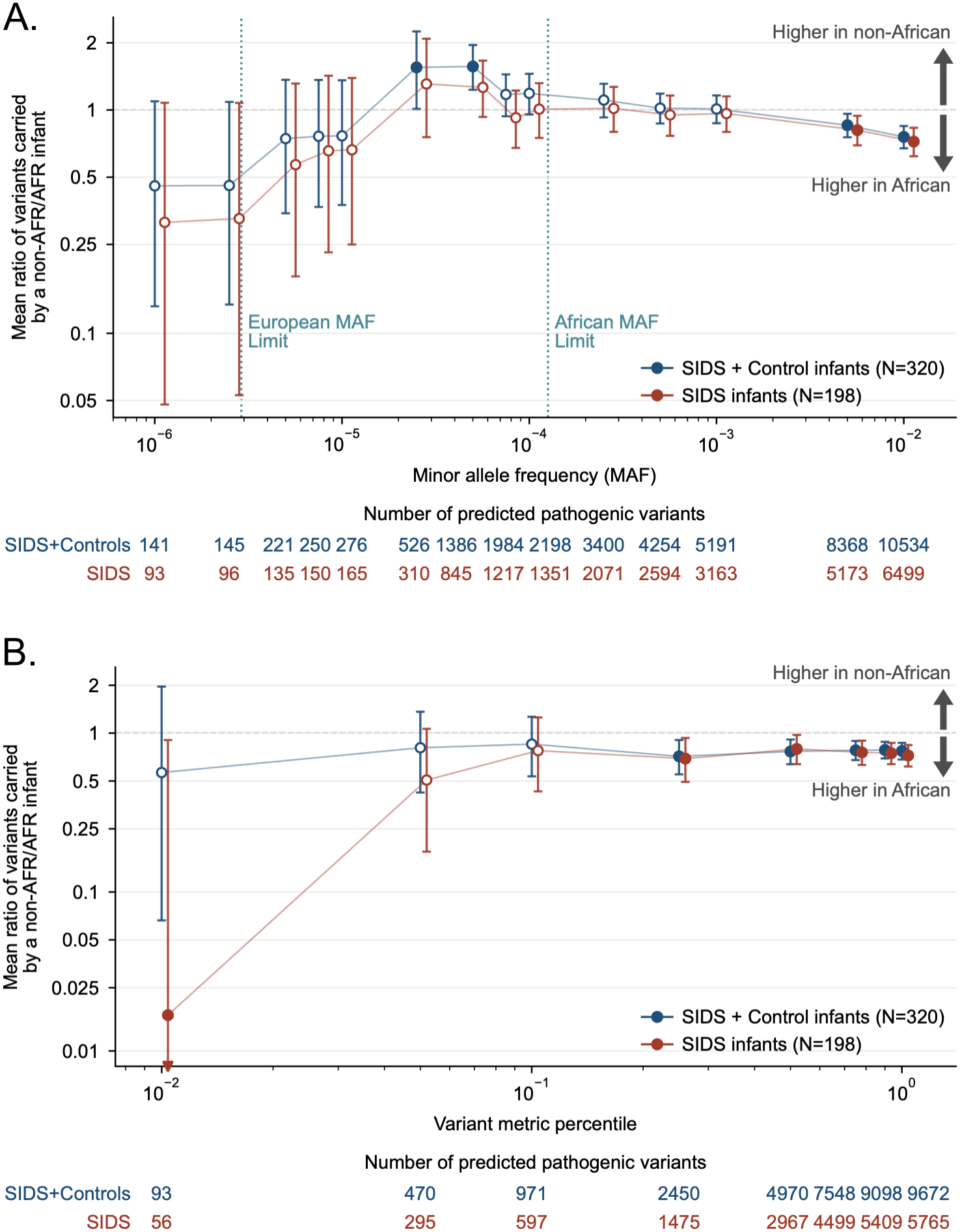
Panels A. and B. show the change the mean ratio of number of predicted pathogenic variants (PPVs) carried by an infant of 0% African genetic ancestry (Non-AFR) compared to a 100% African (AFR) infant as a function of filtering criterion for increasing stringency of pathogenicity in the filtered variant set (x-axis, right to left). Estimates at each filtering threshold were generated using adjusted poisson models (covariates: log(genotype rate), sex, PC2, PC3). Vertical bars are 95% CIs, and filled points indicate analyses where the 95%CI does to not include 1 (unadjusted P<0.05). In A. the filtering criterion is the max gnomAD MAF for 16 exome ancestral groups. In B. the criterion is the top Zth percentile of the AlphaMissense score in the baseline PPV set, which was originally filtered at the most permissive rare variant frequency of max MAF = 0.01. A higher AlphaMissense score is predicted to be more pathogenic. In B. the PPVs are restricted to just Missense (∼98% of the total PPVs).

## DISCUSSION

This project had the goals of advancing our understanding of the rare variant genetic architecture of SIDS and contributing results from an under-represented population (African-American infants) to the corpus of SIDS and SUDI clinical genetics knowledge. We generated and analyzed whole exome genetic data from a unique study in the SUDI research community – the Chicago Infant Mortality Study - which ascertained all sudden infant death cases over 2.5 years in the same county subdivision, in the same age range (up to 1 year), and through the same medical examiner’s office. Combining in silico filtering of variants to increase their probability of pathogenicity, with an empirical search for MAF thresholds that maximized enrichment in the SIDS cases compared to non-SIDS controls under dominant models, we found that an ultra-rare threshold of MAF <2.5×10^-6^ maximized the variant enrichment in SIDS cases for unselected exome genes (+8% cases). This threshold was consistent with the population genetic model which estimated a SIDS-incident variant frequency of about 10^-6^. The majority of these variants were not found in gnomAD 4.1.1 which suggested that they could be enriched for DNMs. When restricted to variants in our curated disease genes, a slightly less rare threshold of MAF <5×10^-5^ was found for maximal SIDS enrichment (+6%). This suggested two largely disjoint sets of dominant variants of ultra rare/private mutations, and that the set of variants in the non-curated genes could harbor new genes for SIDS risk. We found no evidence of systematic enrichment under a recessive model or equivalent digenic model although we cannot rule out the presence of individual variants and genes that have differing penetrance or environment-dependent allele frequencies and are effectively ‘spread’ across multiple MAFs. We found no overlap of our sets of enriched variants with 8 previously published studies of sudden pediatric death, and amongst the hundreds of variants reported across all 9 studies, only three identical variants have ever been reported in two different studies, although different variants have been reported in recurrent genes. Together, these results point to a sudden infant death population genetic model of a subset of infants that are intrinsically susceptible because they carry ultra-rare, private, highly pathogenic variants that are likely de novo mutations, or slightly less rare variants that are present in curated disease genes, eg cardiac-related, but are lower penetrance, perhaps because of an environmental dependency, and are segregating within recent generations (‘clan’ genetics). Collectively, these variants mutate and segregate locally but have high negative fitness and are rapidly selected out of a population as they arise, and therefore there is very little or no overlap of specific predicted pathogenic variants between studies. This implies that meaningful replication will be most successful at the gene rather than the variant level. Finally, we found evidence that African ancestry is associated with a higher burden of rare predicted pathogenic variants, but at ultra-rare thresholds, while the direction was the same, the differences were not statistically significant, and even the large gnomAD database does not contain sample sizes to enable unbiased differential filtering of the rarest variants.

The importance of rare mutations, and particularly de novo mutations, in SUDP cases, has been recognized previously^22,25,53^. Others have also pointed out that SIDS is not a monogenic disorder, and that there is heterogeneity in the set of rare genetic variants that seem to contribute to susceptibility^21^. Our study extends this by empirically determining maximal enrichment thresholds for predicted pathogenic variants rather than choosing a plausible, but still arbitrary, rare variant frequency threshold. In this way, the study data then informs the genetic risk architecture. The population genetic model we outlined has many parameters whose values are unknown, especially the (likely age-dependent) penetrances, but we believe the framework is useful to guide quantitative thinking about the population genetic model of sudden infant death. This disease phenotype is unique since it very directly and obviously impacts genetic fitness and expected population risk allele frequencies.

Unlike some other studies, this genetic study of CIMS recruited local within-birth cohort controls, which meant that the cohort of SIDS and non-SIDS SUDI cases had been prospectively exposed to the same genetic variants from live birth, and any variant could have resulted in an incident SIDS or non-SIDS case. The cases and controls were also sequenced using identical libraries and processed to variant calls through the same bioinformatics pipeline, eliminating technical biases when the cases and controls have been sequenced and subject to different variant-calling pipelines and differential variant discovery because of different depths of sequencing depth^55^. This enabled the identification of sets of genetic variants that predisposed infants to risk of SIDS versus NS-SUDI cases without inclusion of healthy adults or children, or older deceased children as controls, with less risk of false positive pathogenic variant discovery. Unadjusted structural factors that lead to adult survival bias or non-participation bias in the source population study(ies) and that also have a genetic risk component opens the possibility of misattribution of any variants that are depleted post-infancy. Non-participation factors in this category can include chronic debilitating disease; psychiatric and neurocognitive disorders (the healthy volunteer effect)^56^ ^57,58^. This increased confidence that if the variants were etiologic, they created vulnerability during the SIDS risk period as opposed to the same variant being causative post-one year, in older children or young adults. The sets of ultra-rare variants that we identified as enriched in SIDS versus NS-SUDI almost certainly contain false non-pathogenic variants, but we can have more confidence that the observed enrichments are not statistical artifacts of less well-matched controls. While there may be variants that are etiologic for sudden death in both infants and at older ages, comparison of allele frequencies and variant burdens drawn from general adult population databases such gnomAD cannot pinpoint the age range where the alleles were depleted by sudden death. Whether the same risk variants in infants have identical or reduced penetrance at older ages, or even whether there are variants that are operative in older children or young adults but not infants remains an open question and our study design was structured to focus very specifically on SIDS risk. We are agnostic on the question of a SIDS-SUDY continuum.

The other unique aspect of CIMS was that the study ascertained a predominantly African-American population with lower socioeconomic status (labeled as Black race in the original data) from inner city Chicago. This is important because it extends the previous SIDS clinical genetic results to this genetic ancestry group and suggests that the African ancestry SIDS infants are exposed to ultra-rare pathogenic variants under a similar genetic risk model. In our PPV filtering pipeline we required a variant to be rare in 16 genetic ancestry groups helping to mitigate the risk of assuming a single global averaged frequency for a variant primarily based on European-biased data sets, which is later empirically refuted in other ancestries^12^. We were unable to definitely answer the question of whether infants of higher African ancestry on average carry more ultra-rare highly pathogenic variants and this is closely linked to possible differences in germline mutation rates between genetic ancestries, although very recent work suggests are slight and subtle, if they exist at all^59^. As noted, we did not see sharing of any of our identified variants with 8 larger previous studies, but since there was very little variant sharing amongst these studies, our African ancestry SIDS cases that carry dominant ultra-rare pathogenic variants are not different in genetic risk architecture to genetic SIDS subtypes in other ancestries.

Although it was not a goal at the outset, our work also reiterated the fact that African genomes are under-represented in population allele databases. This is been noted in multiple previous studies^10,60,61^, but in this case it reflected the gaps in ancestry-specific allele frequency data for rare- to-ultra-rare variants in Non-African (European) versus African ancestry in the infants, biases that exist because of the source population sizes for different ancestries and singleton minor allele frequency limits. Hence we found allele frequency trends in the number of predicted risk variants carried in non-African compared to African ancestry infants that are questionable, and our results reinforce the need for care in interpreting results that are dependent on population databases where differential continental or subcontinental sample sizes can lead to analysis artifacts.

Of note, we found evidence for one monosomy X Turner syndrome case, a female Black infant diagnosed as a SIDS case. Since the ME autopsy did not identify a congenital heart (or other organ) defect, this did not have obvious structural consequences but does not rule functional deficits, such as high blood pressure or arrythmias ^62,63^. Accordingly, if Turner syndrome is a genetic risk factor for SIDS, the contribution to diagnostic yield is small (here, 1/198 SIDS cases).

Strengths of the study include deep exome sequencing, a reasonable number of both SIDS cases and controls collected from the same live birth cohort, under the same protocol, and sequenced/processed with the same technology; a rigorous and detailed pipeline using modern prediction tools to filter pathogenic variants; mapping of the results to a framework population genetic model. But there are also limitations. The presence of pathogenic germline variants does not provide evidence they were directly causative of an infant’s death and may be incidental. There could be sporadic individual risk variants at higher MAF frequencies that would not be detectable under this empirical approach. We inferred possible DNM variants through missing MAF data in gnomAD because we did not have family trios, on the assumption that these variants had not been sampled previously because they had not arisen. The gnomAD allele frequency data may be missing for other unrelated technical reasons such as local sequencing quality. Like all prior studies of SIDS cases or case/controls with only hundreds of samples, we did not have statistical power to discover new genes or variants that are only pathogenic in a small fraction of the cases or controls, i.e., a highly heterogeneous genetic disease model. Finally, the data does not yet exist to estimate the parameters of the population genetic model, especially the penetrances.

In summary, our study supports a population genetic model of SIDS as a subset of infants that are intrinsically susceptible because they carry ultra-rare, private, highly pathogenic variants. These variants mutate and segregate locally but have high negative fitness and are rapidly selected out of a population as they arise, and therefore there is very little or no overlap of specific predicted pathogenic variants between studies. Greater genetic data sharing will be necessary in the SIDS/SUDI community if there is to be further discovery progress in understanding the genetic architecture of SIDS and expanding beyond the present set of hypothesized genes.

## Data Availability

Summary tables and limited tables of unidentified individual variants are available in the Supplemental Materials for this manuscript. The individual infant data generated in the project is available from the NCBI database of Genotypes and Phenotypes (dbGaP), project accession phs003790.

Mapping, alignment, and variant calling were performed using Illumina DRAGEN (Dynamic Read Analysis for GENomics) V3.10.4, within the Illumina Basespace cloud environment, against the human hg38 graph reference with alternate chromosome masking, and machine learning-enhanced variant calling. DRAGEN V3.10.4 performance characteristics: https://support.illumina.com/content/dam/illumina-support/documents/downloads/software/dragen/release-notes/200016065_01_DRAGEN_3_10_4_Customer_Release_Notes.pdf.

SAMTOOLS: https://github.com/samtools/samtools

KING: https://www.kingrelatedness.com

Variant Effect Predictor: https://useast.ensembl.org/vep

All tabulation and statistical analyses were performed using open-source software python 3.12 and R 4.4.1.

## Acknowledgments

We remain enormously grateful for the participation of all families in CIMS. The identification of eligible deceased infants and collection of autopsy specimens and data would not have been possible without the help of the Chicago Department of Public Health; Cook Country Office of the Medical Examiner; and the following hospitals: Children’s Memorial, Cook County, Michael Reese, Rush-Presbyterian, University of Chicago, University of Illinois at Chicago. This study was funded by the *Eunice Kennedy Shriver* National Institute of Child Health and Human Development (NICHD) grant number R01HD101518. The original funding to establish the CIMS was provided by the *Eunice Kennedy Shriver* National Institute of Child Health and Human Development and the National Institute on Deafness and Other Communication Disorders (contract number NO1-HD-3-3188); and the Centers for Disease Control and Prevention and the Association of Teachers of Preventive Medicine (cooperative agreement number U50/CCU300860-06). The study funders played no role in study design, data collection, data analysis, data interpretation, the writing of the manuscript, or the decision to submit for publication.

## Author Contributions

Program Conceptualization: J.C.M., F.R.H., K.L.K; Project Conceptualization: J.C.M.; Data Curation: M.K.L., C.N., U.N.; Formal Analysis: J.C.M., M.K.L.; Funding Acquisition: J.C.M., F.R.H., K.L.K.; Investigation: C.M.A.; Methodology: J.C.M.; Project Administration: J.C.M., F.R.H., S.O-G.; Resources: P.C., E.F.; Supervision: J.C.M., S.O-G.; Writing-original draft: J.C.M., M.K.L.; Writing-review & editing: J.C.M., F.R.H., S.O-G., K.L.K.

## Supplemental Information

Supplemental information can be found online and includes a supplemental pdf file and a supplemental excel file containing data tables.

## Web resources

ClinVar standards for germline aggregate records (RCV and VCV): https://www.ncbi.nlm.nih.gov/clinvar/docs/clinsig/

