## Supplementary Information for "Insights into the Population Genetics of Sudden Infant Death Syndrome from Exome Sequencing in the Chicago Infant Mortality Study"


**Lubocki MK et al.**


#### SUPPLEMENTAL INFORMATION

*Contents:*


Supplemental Methods

Supplemental Results

Supplemental Figures

References


#### Supplemental Methods

##### *1. Sequence Quality Control*

We obtained whole exome reads from 359 CIMS DNA samples. Sample sequence quality control in DRAGEN identified 1 sample with evidence of excessive contamination in CIMS (24%); 18 samples with discrepancies between the study recorded infant sex and genetically-inferred sample sex (Figure S1); and 12 sample pairs that were inferred to be duplicates using KING. The sex misclassifications and duplicates in CIMS were reviewed against detailed paper autopsy records including appearance of genitalia, recorded race/ethnicity and continental clustering within the PCA genetic ancestry plot; and any known MZ twin relationships. The most parsimonious CIMS sample drop list was 27 samples leaving 332 high quality samples. KING also identified two full sibling pairs and two half sibling pairs. One of the full sibling pairs to shared a birth date but differed in birth weight suggesting fraternal DZ twins. These full and half sibling pairs were retained in the data set.

##### *2. Germline variant annotation and filtering pipeline to predict pathogenicity*

The variant filtering counts at each step prior to the main predicted pathogenic variant filtering process (described in the main text) are shown in Supplemental Table S4. The Matched Annotation from NCBI and EMBL-EBI (MANE) project was designed to converge on a high-confidence, genome-wide transcript set[1]. The MANE Select transcript set includes one well-supported transcript per protein-coding locus while the MANE Plus Clinical set included additional transcripts required to report variants of clinical interest (“Pathogenic” or “Likely Pathogenic”) that cannot be reported using the MANE Select set (https://www.ensembl.org/info/genome/genebuild/mane.html). After filtering variants to those with non-missing MANE_SELECT or MANE_PLUS_CLINICAL, each variant-x-gene combination in the VEP annotated variant file was largely unique except for a small fraction of variants with non-missing dual entries that had differing gene transcripts for MANE_SELECT and MANE_PLUS_CLINICAL because of overlapping or co-located gene transcriptional intervals. These were resolved during the reference isoform/transcript dereplication step.

To select the reference isoform/transcripts for coding genes, we used APPRIS and MANE Select, as their combination has been shown to outperform other methods [2]. APPRIS identifies principal isoforms based on protein structure, functional features, and cross-species conservation [2], while MANE Select prioritizes transcripts based on a combination of experimental and computational data [1]. This is based on the expectation that the main isoform exons are under purifying selection, while exons specific to alternative transcripts are less likely to be.

The VEP file was dereplicated following a recommended hierarchy: (1) APPRIS P:1 and MANE Select, (2) APPRIS P:1, (3) APPRIS P:2, and (4) MANE Select [8]. The filtered VEP file was further refined to retain only genotypes with a genotype quality (GQ) of 20 or greater; and rare variants with an allele frequency $<0.01$, based on data from the The Genome Aggregation Database (gnomAD) [3]. The Ensembl 112 version contained continental population allele frequencies from the gnomAD 2.1.1 exome database which were derived from 125K sequenced exomes https://gnomad.broadinstitute.org/news/2018-10-gnomad-v2-1/). We supplemented this with gnomAD 4.1.1 exome database allele frequencies which were derived from 416K UK Biobank (UKB) and 314K non-UK Biobank sequenced exomes https://gnomad.broadinstitute.org/stats. We joined the CIMS study VEP file to gnomAD

4.1.1 on the unique key CHROM + POS + REF + ALT VCF columns, and checked all allele frequencies against the later v4.1.1 release. Minor allele frequency filtering against gnomAD was performed by identifying the max gnomAD minor allele frequency across 8 ancestries in the UKB and non-UKB exomes separately, or 16 ancestral MAFs in total. We separated the UKB and non-UKB sets because the exome sequencing used different exome sequence library enrichment methods (different coverage) and different bioinformatics processing to call variants. If the gnomAD entry for a variant did not pass internal gnomAD quality checks (gnomAD VCF FILTER != ‘PASS’) we dropped the study variant. Study variants absent from the gnomAD exome database were retained and assigned FILTER=NA (missing) field and a gnomAD allele frequency=NA, but the missing frequency was treated as 0. There were also study VEP variants that matched a gnomAD VCF record but the max gnomAD minor allele frequency across all 16 ancestral groups was found to be 0. These variants were recorded as having variant-level PASS for FILTER check in gnomAD and even though they technically had a VCF record, we referred to all of these as ‘not present’ or ‘not having a match’ in gnomAD.

Variants were then categorized into two classes: missense variants (MVs) and protein-disruptive variants (PDVs); the latter included all consequences in the HIGH IMPACT group that did not contain the term ‘missense_variant’. There were only 2 types of consequence that contained this term:

‘missense_variant’

‘missense_variant,splice_region_variant’

The latter term accounted for approximately 2% of the total variants while the former was about 90%. To separate these terms by transcript would have required de novo transcript alignment and therefore we elected to classify the ‘missense_variant,splice_region_variant’ variants conservatively in our missense class and we required these variants to pass a SpliceAI filter similar to PDVs (described below). Each class underwent an independent filtering pipeline to enrich for the most likely pathogenic variants.

The Ensembl IMPACT classification was applied to assess the predicted severity of each variant, aligning with SNPEff predictions [4]. For PDVs, only HIGH IMPACT variants were retained, as they are expected to cause protein truncation, loss of function, or nonsense-mediated decay. For missense variants, both HIGH and MODERATE IMPACT categories were included, as MODERATE variants can still affect protein effectiveness, while LOW IMPACT variants were excluded as they are generally considered benign or unlikely to affect protein behavior.

To further evaluate the potential pathogenicity of missense variants, we annotated variants using VEP plugins for Rare Exome Variant Ensemble Learner (REVEL) [5] and AlphaMissense [6]. REVEL is an ensemble method for predicting the pathogenicity of missense variants based on a combination of scores from multiple individual tools including MutPred, FATHMM, VEST, PolyPhen, SIFT, PROVEAN, MutationAssessor, MutationTaster, LRT, GERP, SiPhy, phyloP, and phastCons [5]. It provides scores in the range 0-1 for all missense variants in dbNSFP v2.7 [7] a database of all potential nonsynonymous single-nucleotide variants in the human genome and higher scores indicate a greater likelihood of pathogenicity. Following the Association for Clinical Genomic Science (ACGS) (ACGS best practice guidelines for variant classification in rare disease. 2024. Available: https://www.acgs.uk.com/media/12533/uk-practice-guidelines-for-variant- classification-v12-2024.pdf) recommendations, we applied a REVEL threshold of ≥0.7 to prioritize higher accuracy predictions.

If a variant was not scored by REVEL, we applied AlphaMissense, a deep learning model developed by Google DeepMind that predicts the pathogenicity of single nucleotide missense variants [6]. The recommended threshold of ≥0.564, ensuring 90% accuracy for pathogenic variants, was used. Variants not scored by either REVEL or AlphaMissense were excluded from further analysis.

PDVs were assessed using LOFTEE [3] and LOEUF [3] to identify loss-of-function PDVs. If a variant was not assessed by one of the tools it was required to be predicted as likely pathogenic by another to pass the pipeline. LOFTEE is designed to annotate stopgained, splice site-disrupting, and frameshift PDVs, distinguishing high-confidence predicted loss-of-function (pLoF) variants from annotation artifacts while identifying potential splice variants outside essential splice sites. Its filtering strategy is conservative, prioritizing specificity. We excluded all low-confidence (LC) variants and retained only high-confidence (HC) and other splice (OS) variants. The loss-of-function observed/expected upper bound fraction (LOEUF) score is a continuous metric designed to quantify a gene’s intolerance to loss-of-function variation. The score ranges from 0 to 1, with lower values indicating a lower likelihood that the protein can tolerate the disruptive effects of a variant. We applied a recommended threshold of ≤0.35 for gnomAD v2 to identify likely pathogenic variants (https://gnomad.broadinstitute.org/news/2024-03-gnomad-v4-0-gene-constraint/).

For both MVs and PDVs, SpliceAI [8] was used to assess potential splicing effects, as recommended by ACGS. SpliceAI is a deep neural network developed by Illumina that predicts splice junctions from pre-mRNA transcript sequences and serves as a primary tool for splicing variant interpretation. It generates scores from 0-1, with higher scores indicating a stronger likelihood of identifying a splice variant. The ACGS-recommended threshold of ≥0.2 was applied to identify predicted splice-altering variants from the VEP annotation. SpliceAI annotates only single nucleotide variants (SNVs) and simple insertions or deletions (INDELs) where the reference (REF) or alternate (ALT) allele consists of a single base. However, it does not annotate variants near chromosome ends, deletions exceeding twice the input parameter -D, or those inconsistent with the reference FASTA file.

Post-hoc, we manually reviewed the total counts of predicted risk variants and noted that selected HLA-region variants were present at high frequency. We found 5 HLA variants flagged as a possible low quality site in gnomAD v2.1.1 and/or with inconsistent allele frequencies and each of the variants were found to have a MAF of >0.01 in at least one ancestry from either exome or genome sequencing in v4.1.1 and dropped these. The possible low quality sites were flagged for the following variants:

HLA-DRB1 rs16822805 6_32584172_C_G
Low quality site flag in gnomAD v2.1.1; AFR MAF > 0.01 in r4.1.0

HLA-DRB5 rs140580884 6_32522067_C_T
Low quality site flag in v2.1.1; EUR MAF > 0.01 in r4.1.0

HLA-B rs41556614 6_31356784_A_G
Warning site flag in v2.1.1; low quality site flag in v4.1.0

HLA-DRB5 rs202197820 6_32522110_G_C
low quality site flag; All exome MAF > 0.01 in v4.1.0

HLA-DRB1 rs1059572 6_32584314_G_T
Very different MAF in gnomAD exome/genome in r2.1.1; AFR and EAS exome MAF > 0.01 in v4.1.0

##### *3. Testing case vs control association of collapsed sets of rare variants*

Under the population genetic model of sudden death described in the main text, the expected risk allele frequency of variant k in the SIDS cases from the live birth cohort, $\mathrm{q}_{\mathrm{k}}^{(\mathrm{SIDS})}$ is:

$$q_k^{(SIDS)} \equiv f_k^{(SIDS)} = \frac{q_k^{(0)} \; P_k^{(SIDS)}}{I^{(SIDS)}} \tag{S1}$$

Similarly for non-SIDS SUDI ‘controls’ :

$$q_k^{(NS)} \equiv f_k^{NS} = \frac{q_k^{(0)} \; P_k^{(NS)}}{I^{(NS)}} \tag{S2}$$

The variant frequency of variant k in a general population database such as 1000 genomes or gnomAD is given by:

$$q_k^{(database)} = W_k \, q_k^{(Y)} \approx$$

$$W_k \, q_k^{(0)} \left[ 1 - P_k^{(SIDS)} - P_k^{(NS)} - P_k^{(ODI)} \right] \left[ 1 - P_k^{(SUDY)} - P_k^{(ODY)} \right] \tag{S3}$$

where $W_k$ is a variant-dependent database selective ascertainment factor relative to the live birth cohort. We wish to test whether the mean number of rare or ultra rare PPVs carried by an infant is higher in the SIDS cases versus the controls.

Let there be K variants, with allele frequency $q_k^{(case)}$ for variant k in cases and $q_k^{(ctrl)}$ in controls. For individual $\mathrm{i}$, let $\mathrm{G_{ik}} \in \{0,1,2\}$ be the number of copies of variant $\mathrm{k}$, and define the burden:

$$Y_i = \sum_{k=1}^{K} G_{ik} \tag{S4}$$

Since the mean $\mathrm{E[G_{ik}]} = 2q_k^{(case)}$ in cases and similarly controls,

$$\mu_{\text{case}} = 2\sum_k q_k^{(case)} \; ; \; \mu_{\text{ctrl}} = 2\sum_k q_k^{(ctrl)} \tag{S5}$$

Under carrier (dominant) coding each variant is coded under a dominant indicator $\mathrm{I_{ij}} = 1(\mathrm{G_{ik}} \geq 1) \in \{0,1\}$. For rare variants ($\mathrm{q_k} \ll 1$), the quadratic term $\mathrm{q_k^2} \approx 0$ is negligible, and both additive and dominant locus codings yield $\mathrm{\mu_y} \approx 2\sum_{\mathrm{k=1}}^{\mathrm{K}} q_k^{(y)}$. For a case-control study of sudden infant death to test association with sets of rare variants, each individual is dichotomized as a carrier ($\geq \mathbf{1}$ allele) or non-carrier of at least one qualifying variant and the standard carrier table is [9,10]:

| | Carrier ($\geq 1$ qualifying allele) | Non-carrier | Total |
|---|---|---|---|
| Cases | $\mathrm{a}$ | $\mathrm{n}_{case} - \mathrm{a}$ | $\mathrm{n}_{case}$ |
| Controls | $\mathrm{b}$ | $\mathrm{n}_{ctrl} - \mathrm{b}$ | $\mathrm{n}_{ctrl}$ |
| Total | $\mathrm{m}$ | $\mathrm{N} - \mathrm{m}$ | $\mathrm{N}$ |

For independent variants (linkage equilibrium) under HWE, the probability that a case carries at least one qualifying allele is

$$\hat{c}_1 = 1 - \prod_k \left(1 - q_k^{(case)}\right)^2 \approx 2\sum_k q_k^{(case)} \quad \text{(rare variants)} \tag{S6}$$

and similarly, $\mathrm{\hat{c}_0} \approx 2\sum_k q_k^{(ctrl)}$ for controls, and $\mathrm{\hat{c}} = \mathrm{m/N}$.

##### *3.1 Poisson log-linear count model*

With a single case/control indicator variable, the poisson GLM is

$$\log E[Y_i] = \beta_0 + \beta_1 x_i \tag{S7}$$

with $\mathrm{x_i} = 1$ for cases and $\mathrm{x_i} = 0$ for controls. With only one binary covariate the model is saturated in the group, so the maximum-likelihood estimates set the fitted means equal to the observed group means:

$$e^{\hat{\beta}_0} = \bar{Y}_{\text{ctrl}} = 2 \sum_k \hat{q}_k^{(ctrl)} \;\; ; \quad e^{\hat{\beta}_1} = \frac{\bar{Y}_{\text{case}}}{\bar{Y}_{\text{ctrl}}} = \frac{\sum_k \hat{q}_k^{(case)}}{\sum_k \hat{q}_k^{(ctrl)}} \tag{S8}$$

Hence the Poisson GLM reproduces the two group means exactly and each group mean is twice the sum of the allele frequencies in that group. The intercept gives the summed allele frequency in controls, and the exponentiated group coefficient (mean count ratio) is the ratio of summed allele frequencies in cases to that in controls.

This holds exactly when every individual is genotyped at every variant but with missing genotypes the per-variant denominators differ and the equality becomes approximate. In the full models we included a log(number of variants genotyped) term to adjust for missing genotypes.

##### *3.2 Fisher’s exact test on a 2×2 burden table*

The Fisher p-value depends on the variant allele frequencies only through their sums in each group (the cumulative allele frequency), together with the sample sizes. When qualifying variants are rare, Fisher’s test on the burden table is essentially the exact, conditional version of the Poisson mean count ratio test above, and its effect parameter, the odds ratio, is approximately $\sum_{\mathrm{k}} \mathrm{p_k} / \sum_{\mathrm{k}} \mathrm{q_k}$.

Since Fisher conditions on both margins, under $H_0$, $a$ is hypergeometric, and the one-sided p-value is:

$$P = \sum_{x \geq a} \frac{\binom{m}{x}\binom{N-m}{n_{case}-x}}{\binom{N}{n_{case}}} \tag{S9}$$

The two-sided version sums the probabilities of all tables that are at most as probable as the observed one. In either case the p-value is a function of $(\mathrm{a}, \mathrm{m}, \mathrm{n}_{\mathrm{case}}, \mathrm{n}_{\mathrm{ctrl}})$ and the observed carrier fractions $\hat{\mathrm{c}}_1, \hat{\mathrm{c}}_0$, which for rare variants are approximately $2\sum \hat{q}_k^{case}$ and $2\sum \hat{q}_k^{crtl}$. Under the alternative, the conditional distribution of $a$ given $m$ is Fisher’s noncentral hypergeometric with parameter equal to the carrier odds ratio which for rare variants reduces to [11]:

$$\psi = \frac{c_1/(1-c_1)}{c_0/(1-c_0)} = \frac{\sum_k q_k^{(case)}}{\sum_k q_k^{(ctrl)}} \frac{(1-\sum_k q_k^{(ctrl)})}{(1-\sum_k q_k^{(case)})} \approx \frac{\sum_k q_k^{(case)}}{\sum_k q_k^{(ctrl)}} \tag{$S$10}$$

This is approximately the Poisson rate ratio $e^{\beta_1}$, so it inherits the same properties as the Poisson noncentral parameter. As the sample size $N \to \infty$ the exact hypergeometric distribution converges such the Fisher p-value is related to the two-proportion logistic score Z-statistic [11,12]:

$$Z_{\mathrm{Score}} = \frac{U(0)}{\sqrt{I(0)}} = \frac{\mathrm{c}_1 - \mathrm{c}_0}{\sqrt{\mathrm{c}(1-\mathrm{c})\left(\frac{1}{n_{case}} + \frac{1}{n_{ctrl}}\right)}} \propto \sum_k q_k^{(case)} - \sum_k q_k^{(ctrl)} \tag{S11}$$

$$p_{\mathrm{Fisher}} \to 2\Phi(-|Z_{\mathrm{Score}}|) \tag{$S$12}$$

and under $\mathrm{H}_0$, $\mathrm{c} = \mathrm{m}/\mathrm{N}$. Whether the chosen test non-centrality parameter is proportional to a ratio or a difference, the essential point is that a significant null hypothesis test of rare allele burden depends on the relative magnitudes of $\sum_k q_k^{(case)}$ versus $\sum_k q_k^{(ctrl)}$.

### Supplemental Results

#### *1. Identical variants reported in different studies*

Across all studies with variant-level data, including this study, 3 identical variants (same gene, cDNA and protein change; matching genomic coordinates where reported) were observed in two different studies. The evidence on whether each pair represents the same decedent enrolled in 2 cohorts, or 2 unrelated individuals, is summarized below.

##### *SCN1A*: c.182T>C p.Leu61Pro GRCh37 2:166929950 A>G (NM_001165963)

Koh 2022: case 343 (F, 20 mo, SUDC; LP; called de novo) [13]
Halvorsen 2021: SUDCRRC-010 (SUDC; transmitted from a mosaic parent) [14]

Koh states this child’s family (male sibling with Dravet syndrome) was reported previously by Halvorsen et al., Genet Med 2016 (mosaic mutations).

- Same variant, same SUDC age group, both pediatric trio studies.
- Koh’s ‘de novo’ call is consistent with low-level parental mosaicism missed by standard exome; Halvorsen reports it as parental-mosaic.

Likely the same participant.

##### *TNNI3:* c.574C>T p.Arg192Cys GRCh37 19:55663261 G>A; rs727503499

Webster 2021: patient 2 (HCM; LP; de novo; cohort age 1-45 y) [15]
Halvorsen 2021: SUDCRRC-037 (SUDC; LP; de novo; myocyte hypertrophy/disarray, increased heart weight) [14]

- Both de novo, in a child >1 y, with cardiac hypertrophy.
- The only de novo P/LP variant in Webster (31 trios); one of 8 in Halvorsen.
- Different ascertainment: Webster = prospective consortium of >60 coroner/ME offices in 24 states (2015-2019); Halvorsen = NYU SUDC Registry (family enrolment).

Indeterminate, and cannot exclude the same participant.

##### *SCN10A:* c.2617G>A p.Val873Met GRCh37 3:38770056 C>T (NM_006514)

Koh 2022: case 194 (VUS; SUDP, age/sex not reported) Supplementary Table S2 [13]
Bard 2024: 1 SUID infant (<1 y) [16]

- Koh cases partly from San Diego County ME (2012-2020); Bard samples mostly NIH NeuroBioBank (deaths 1992-2017) - overlapping years; NBB sample origin not stated or unknown.

- Bard *SCN10A* carriers each also had an *ANK2* or *SLMAP* variant; Koh case 194 has only the *SCN10A* variant, although *ANK2* and *SLMAP* were on Koh’s gene panel (filter differences could explain this).
- Variant is rare in gnomAD.

Probably independent, but overlap not excluded.

### Supplemental Figures

**Figure S1.** Digital cytogenetic plot of the normalized ratio of X/Autosome versus Y/Autosome read counts for the CIMS study samples. Top left red glyphs are the misclassified female samples (1.) and similarly blue samples in the bottom right (2.). The contaminated sample (3.) and putative X0 sex aneuploid sample are also shown.

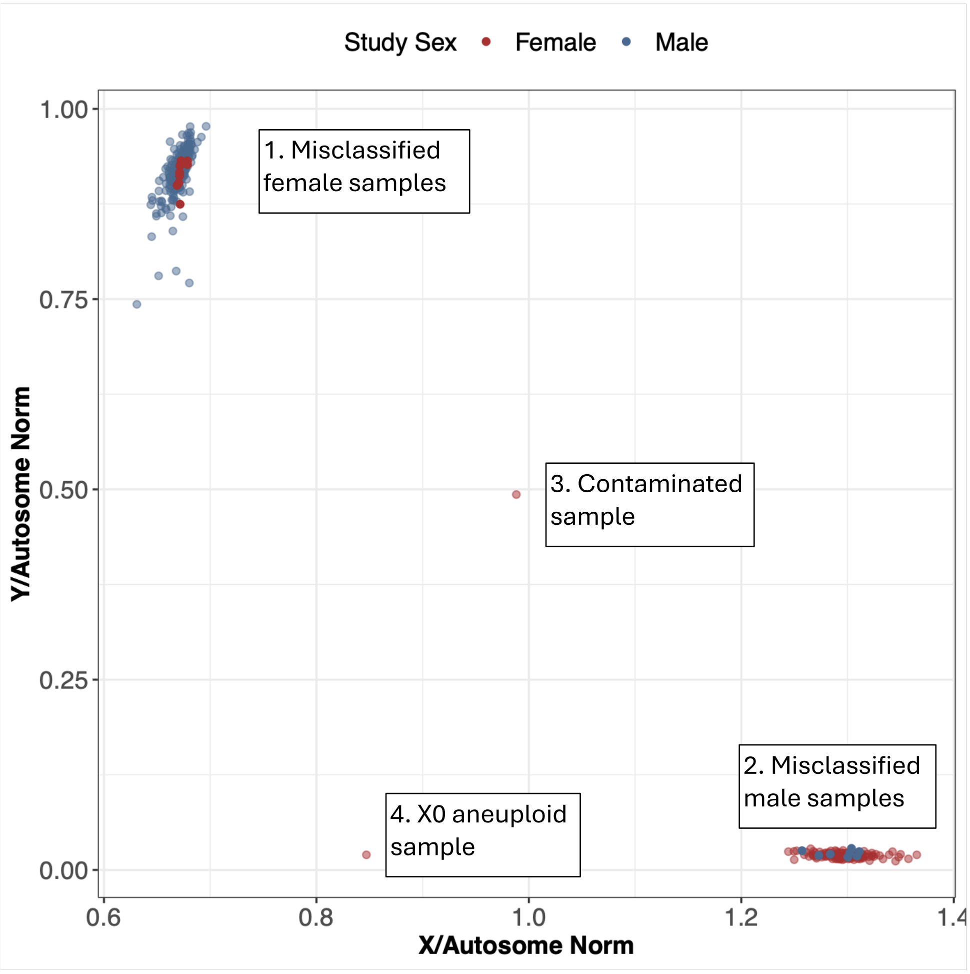
